# Deep learning of multi-year routine clinical data identifies five lupus disease clusters with distinct clinical, serological, and cellular profiles

**DOI:** 10.64898/2026.12.09.26370091

**Authors:** Evgenios Kladis, Cécile Trottet, Laura Ceglarek, Dominic P. Caspar, Yves Zurbuchen, Marten Trendelenburg, Frauke Förger, David Spoerl, Camillo Ribi, Alice Horisberger, Urs C. Steiner, Carlo Chizzolini, Anne-Katrin Pröbstel, Miro E. Raeber

## Abstract

Systemic lupus erythematosus is a highly heterogeneous chronic disease: many patients do not respond to treatment, remission is often difficult to reach, and no single visit shows can predict how the disease will evolve. We applied a longitudinal autoencoder to routine clinical and laboratory data from 622 patients in a multicenter cohort followed for a median of five years. Five disease courses emerged, whose profiles were reproduced in held-out patients and persisted at later visits. Without histology or predefined courses, the model separated serological from clinical activity and active renal disease from chronic renal damage. The courses differed in flares, biopsy-proven lupus nephritis, and in organ damage only partially dependent on disease duration. A classifier trained on features at inclusion correctly assigned 57% of held-out patients to each disease course, 19% more than naively assigning every patient to the most common one. This suggests phenotypes can be identified early. In an exploratory analysis, three courses showed distinct B cell and regulatory T cell profiles in line with their clinical course. These findings can help stratify patients by disease course to disease endotypes, to match monitoring and inform treatment selection tailored to the trajectory a patient is likely to follow.

## Introduction

Systemic lupus erythematosus (SLE) is a chronic autoimmune disease with pronounced clinical and immunological heterogeneity^1^. It differs between patients in the organs it affects and, within a patient, in its activity over time^2,3^. Treatment is chosen according to organ involvement and severity, mainly focusing on renal versus non-renal disease, and aims for remission or low disease activity^4–6^. Time spent in these low disease activity states is associated with less accrual of organ damage^7^, but the treatment endpoints are often missed. Depending on the definition, remission was achieved at only 4.6% to 35.8% of visits in an Asia Pacific Lupus Collaboration cohort^8^. Similarly, in phase 3 trials of belimumab, anifrolumab, voclosporin, obinutuzumab, dapirolizumab pegol, and telitacicept, about a quarter to three-fifths of the patients who received the drug in addition to standard therapy did not reach the primary endpoint^9–15^. Low-dose interleukin-2 (IL-2), an investigational treatment, lowered disease activity scores in a meta-analysis, but its controlled trials reached statistical significance only in part^16^. More robust methods to stratify patients, beyond organ involvement and severity, are therefore needed. Grouping patients by the manifestations they have ever experienced has so far notbeen sucessfully applied to this purpose. In a study of 1,196 patients, the items of the European Alliance of Associations for Rheumatology (EULAR)/American College of Rheumatology (ACR) classification criteria, recorded as ever or never present, were only weakly associated across organ systems, and cluster analysis found no defined subsets of SLE^17^.

Oneadditional dimension to include is the course of the disease, which carries information that a single visit does not. Clinicians distinguish relapsing-remitting, chronically active, and long quiescent patterns of disease activity^3,18^. Lastly patients whose disease remained active over ten years and that accrued the most damage are often classified seperately^19^. In serologically active clinically quiescent (SACQ) SLE, anti-double-stranded DNA (anti-dsDNA) antibodies, low complement, or both persist without clinical activity^20,21^. These patterns are based on predefined rules applied to a global activity, alone or together with one or two serological markers. None of them describes how organ manifestations, serological markers, and other laboratory values longitudinally evolve together.

Unsupervised data-driven analyses do not pre-define the groups but derive them from the data. Cluster analyses of clinical features repeatedly return a mild group with mainly mucocutaneous or articular disease and a severe group with nephritis^22–24^. Clustering at diagnosis and again at the last visit^22^, or measuring autoantibodies at three visits^25^, adds time points but ignores longitudinal dependencies between them. Blood transcriptomes, alone^26,27^ or combined with plasma mediators^28^, separate patients by interferon, plasmablast, and neutrophil signatures, but they require assays outside routine care, and in adults, clinical features were largely similar across the resulting groups^28^. Longitudinal models have followed few prespecified measures, mostly activity scores^29,30^, or have grouped patients by gene expression over time^31^. In the closest precedent for a multivariate view, the time courses of 13 routine laboratory values and four serum biomarkers were clustered with a dynamic time warping (DTW) distance in 101 patients^32^.

Neural networks can compress the incomplete series of values that cohort visits produce into embeddings, so that patients with similar series can be grouped^33,34^. This approach, representation learning, has grouped patients by their course in Alzheimer’s and Parkinson’s diseases^34^ and, with an approachl similar to ours, in systemic sclerosis^35^. In SLE, recurrent neural networks have mostly served to predict single outcomes such as damage^36^ or renal flare^37^. It is not known which courses appear when the disease activity items and laboratory values of cohort visits are followed together over several years; to our knowledge, no study has used representation learning on such visit data to group patients with SLE by their disease course. Circulating and cutaneous immune cells of patients with SLE have been profiled in depth^38^, including in studies that related circulating immune cells to the disease course, but these studies started from the cells, grouping patients by immune cell profiles and then comparing their clinical course^39,40^.

Here, we investigated SLE-courses that emerge from the clincial visits of a cohort if no course pattern is defined in advance. We studied 622 patients in the Swiss SLE Cohort Study (SSCS)^41,42^, a prospective cohort at eight centers with yearly visits. We trained a longitudinal autoencoder on routinely collected data including the items of the SLE Disease Activity Index (SLEDAI), the laboratory values of each visit, and variables recorded at inclusion, with an auxiliary task that predicted the organ domains involved and grouped the patients into trajectory clusters by consensus clustering of their embedded trajectories. We examined whether the models agree on the clusters and whether the cluster profiles are also seen in held-out patients and at later visits. We then asked whether the clusters differ in ancestry, organ damage, and renal histology, which were not model inputs. Furthermore, we investigated remission patterns in patients per treatment and cluster, and whether the first cohort visit robustly predicts the cluster membership of a patient. In an exploratory analysis, we compared circulating B and T cells from patients of three clusters with those of healthy controls. Without predefined rules and using common clinical data, the trajectory clusters recovered clinically meaningful disease courses, including a frequent course of persistently low complement with mild clinical activity and separate courses of active renal disease and of established renal damage. These courses differed in flare frequency and organ damage, which makes the disease course a candidate for stratifying patients by their risk of flares and damage.

### A national SLE cohort with multi-year follow-up

The SSCS^42^ is a prospective multicenter cohort that has enrolled SLE patients at eight Swiss centers since April 2007, with yearly study visits and additional visits at flares (**Methods**). At data extraction in June 2024, the cohort comprised 889 patients with SLE and 4,223 visits. We analyzed the 622 patients with at least one follow-up visit, after excluding 248 patients with a single visit and 19 patients who were antinuclear antibody (ANA)-negative (n = 8) or had no ANA result recorded (n = 11) (**Figure 1A**). To avoid over-representing patients with long follow-up, we modeled each patient’s first seven visits (median 5 visits per patient, interquartile range [IQR] 3–7 visits), which covered a median observation period of 5.0 years (IQR 2.7–6.5 years) at a median interval of 13.6 months between visits (IQR 11.7–20.2 months; **Figure 1B**). Patients were randomly split, stratified by number of visits, into a training set (90%, n = 559) and a held-out set (10%, n = 63) used to assess reconstruction and cluster reproducibility (**Figure 1A)**. Over the modeled visits 1–7, at least one of the 24 SLEDAI items was not recorded in 34% of visits, most often proteinuria (18.6%), urinary casts (18.2%), and anti-dsDNA antibodies (17.7%) (**Figure S1A**). For descriptive statistics and figures, missing items were scored as absent, and the SLEDAI was computed from the remaining item set; the 6% of visits without any recorded item received no score. Scores computed from complete item sets and scores with at least one imputed item did not have significantly different distributions (Kolmogorov–Smirnov test 0.34, p > 0.05) (**Figure S1B**). The SSCS thus provides multi-year trajectories of routinely collected clinical and laboratory data for 622 patients from eight centers, with later visits and a held-out set reserved for testing.

**Figure 1.**
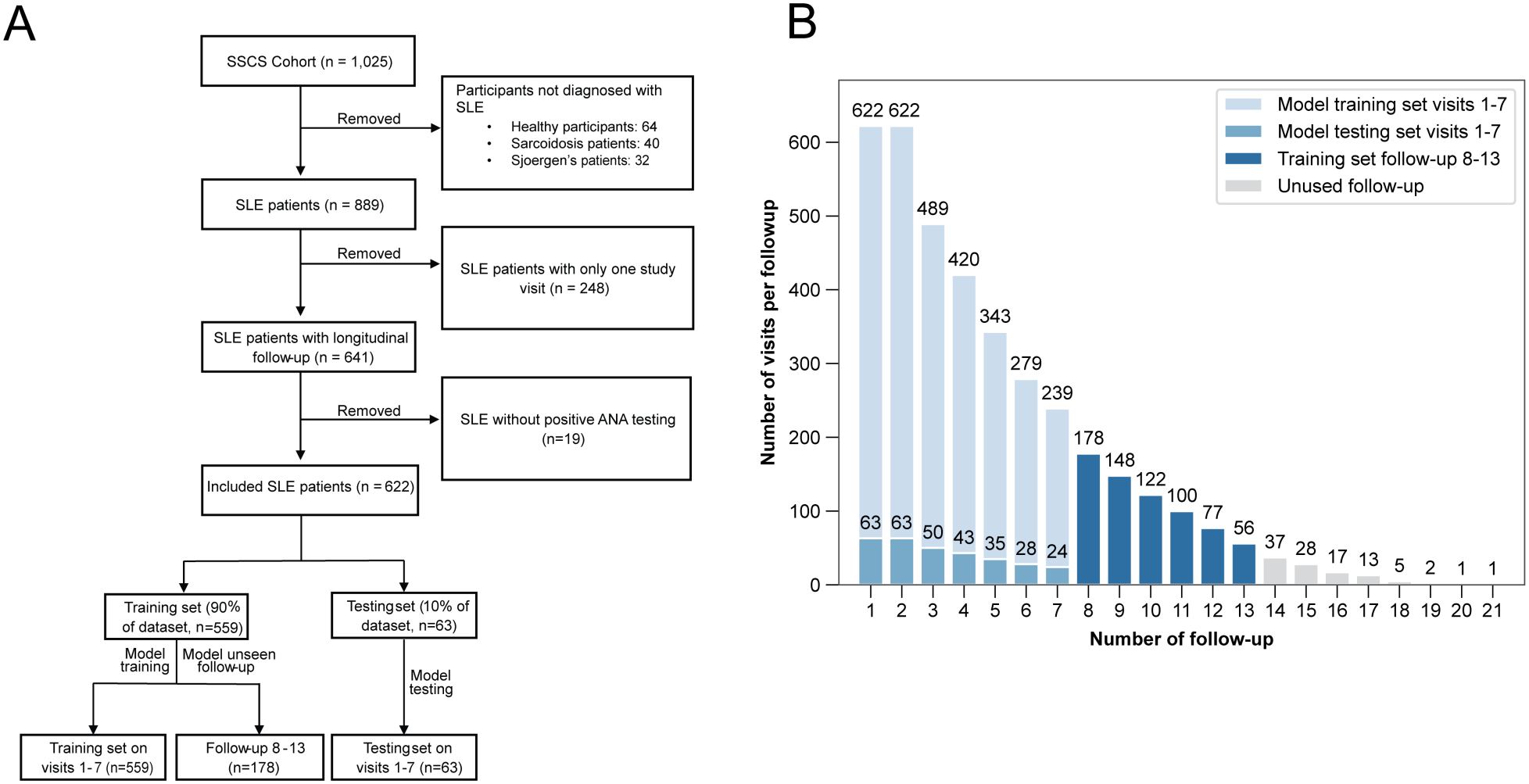
Study STROBE plot and distribution of study visits. (**A**) Flow of participants from the Swiss SLE Cohort Study (n = 1,025) to the 622 analyzed patients. Participants without SLE, 248 patients with a single study visit, and 19 patients without a documented positive ANA were excluded. Visits 1–7 of all 622 patients were used for trajectory modeling; the patients were split, stratified by number of visits, into a training set (n = 559) and an internal held-out set (n = 63). The 178 training patients with at least eight visits contributed their visits 8–13 to the follow-up investigation of derived clusters. (**B**) Number of total analyzed visits by total number of followups. Colors indicate how a patient’s visits were used: one visit per patient per followup, visits 1–7 only (n = 3014 visits, 622 patients) either for training or testing, additional training-set patient visits 8–13 held back for the later-visit check (n = 681 visits, 178 patients), and additional visits beyond 13 not used (n = 104 visits). See also Table 1. ANA, antinuclear antibody; SLE, systemic lupus erythematosus.

**Table 1.** Characteristics of the 622 patients at inclusion into the Swiss SLE Cohort Study.

| Characteristic | Patients (N = 622) |
|---|---|
| Age (years) |  |
| Median (IQR) | 42 (31–53) |
| Female sex — no. (%) | 524 (84.2) |
| Ancestry — no. (%) |  |
| European | 492 (79.1) |
| Asian | 52 (8.4) |
| African | 40 (6.4) |
| Other or mixed | 35 (5.6) |
| Unknown | 3 (0.5) |
| Disease duration (years) |  |
| Median (IQR) | 2.8 (0.62–8.56) |
| SLEDAI score |  |
| Median (IQR) | 4 (2–9) |
| Range | 0–42 |
| Anti-dsDNA antibodies — no. (%) | 226 (42) |
| Low complement — no. (%) | 212 (39) |
| SDI score — median (IQR) | 0 (0–1) |
| Biopsy-proven lupus nephritis, ever — no. (%) | 96 (15) |
| Treatment received during visits 1–7 — no. (%) |  |
| Glucocorticoids | 411 (66) |
| Azathioprine | 207 (33) |
| Methotrexate | 131 (21) |
| Mycophenolate mofetil | 206 (33) |
| Belimumab | 106 (17) |
| Rituximab | 76 (12) |
| Smoking during visits 1–7 — no./total no. (%) | 212/610 (34.8) |
| Hospital admission during visits 1–7 — no./total no. (%) | 241/616 (39.1) |
| Study visits per patient — no. |  |
| Median (IQR) | 5 (3–7) |
| Study visits per patient — years |  |
| Median (IQR) | 5.0 (2.7–6.5) |
| Interval between visits — months |  |
| Median (IQR) | 13.6 (11.7–20.2) |
| Center — no. (%) |  |
| St. Gallen (KSSG) | 209 (33.7) |
| Geneva (HUG) | 132 (21.2) |
| Lausanne (CHUV) | 121 (19.4) |
| Basel (USB) | 78 (12.5) |
| Bern (Inselspital) | 45 (7.2) |
| Zurich | 23 (3.7) |
| Other | 14 (2.3) |

### The study cohort represents typical SLE disease and demographic features

Immunological (71%), mucocutaneous (52%), renal (49%), and musculoskeletal (39%) manifestations were the most frequent SLEDAI domains recorded at any of visits 1–7; neuropsychiatric items occurred in 16% of patients, or 7% when lupus headache was excluded. At inclusion, the same four domains were the most frequent, at lower frequencies (**Figure 2A**). At the item level and whether each item was ever present between visits 1–7, low complement (53%) and high anti-dsDNA antibodies (52%) were the most frequent items, followed by arthritis (37%), rash (35%), and the renal items hematuria, pyuria, and proteinuria (26–27%) (**Figure 2B**). Items co-occurred in patients within domains: the four renal items pyuria, urinary casts, proteinuria, and hematuria were correlated with each other, as were pleurisy and pericarditis, organic brain syndrome and psychosis, and leukopenia and thrombocytopenia. Hierarchical clustering of the item correlation profiles largely recovered the organ-domain grouping (**Figure 2C**; **Methods**), supporting the use of domains to summarize disease manifestations. Disease activity was mostly low: 56% of visits had a SLEDAI below 4, while 20% had a score of 8 or higher; a flare, defined as an increase in SLEDAI of 3 or more points between consecutive visits, occurred in 18% of transitions between two visits, 3% of which were severe flares with SLEDAI ≥ 13 (adapted from SELENA-SLEDAI Flare Index (SFI)^43^) (**Figure 2D**).A Systemic Lupus International Collaborating Clinics/ACR Damage Index (SDI)^44^ was documented in 85% of patients; 48% of these had no damage and 11% had an SDI of 4 or more at the last assessment (**Figure 2E**). Disease duration increased with damage, from a median of 6.5 years in patients without damage to 17 years in those with an SDI of 4 or more (**Figure 2F**), consistent with the cumulative nature of the index and the contribution of age and glucocorticoid exposure^45^. The patients (median age at inclusion 42 years; **Figure 2G**) were predominantly of European ancestry (79%); 127 were of Asian (52), African (40), or other or mixed (35) ancestry (**Figure 2H and Table 1**). In line with published cohorts^25,26,29^, after averaging for each patient disease activity over visits 1–7, median cohort SLEDAI was significantly higher in patients of African (median SLEDAI 5.4; p < 0.01) and of other or mixed ancestry (median SLEDAI 5.5; p < 0.01) than in patients of European ancestry (3.2), with a smaller difference for patients of Asian ancestry (4.6) (**Figure 2I**)^46^; it was also marginally higher in women than in men (3.8 versus 2.8; p < 0.05), in patients

**Figure 2.**
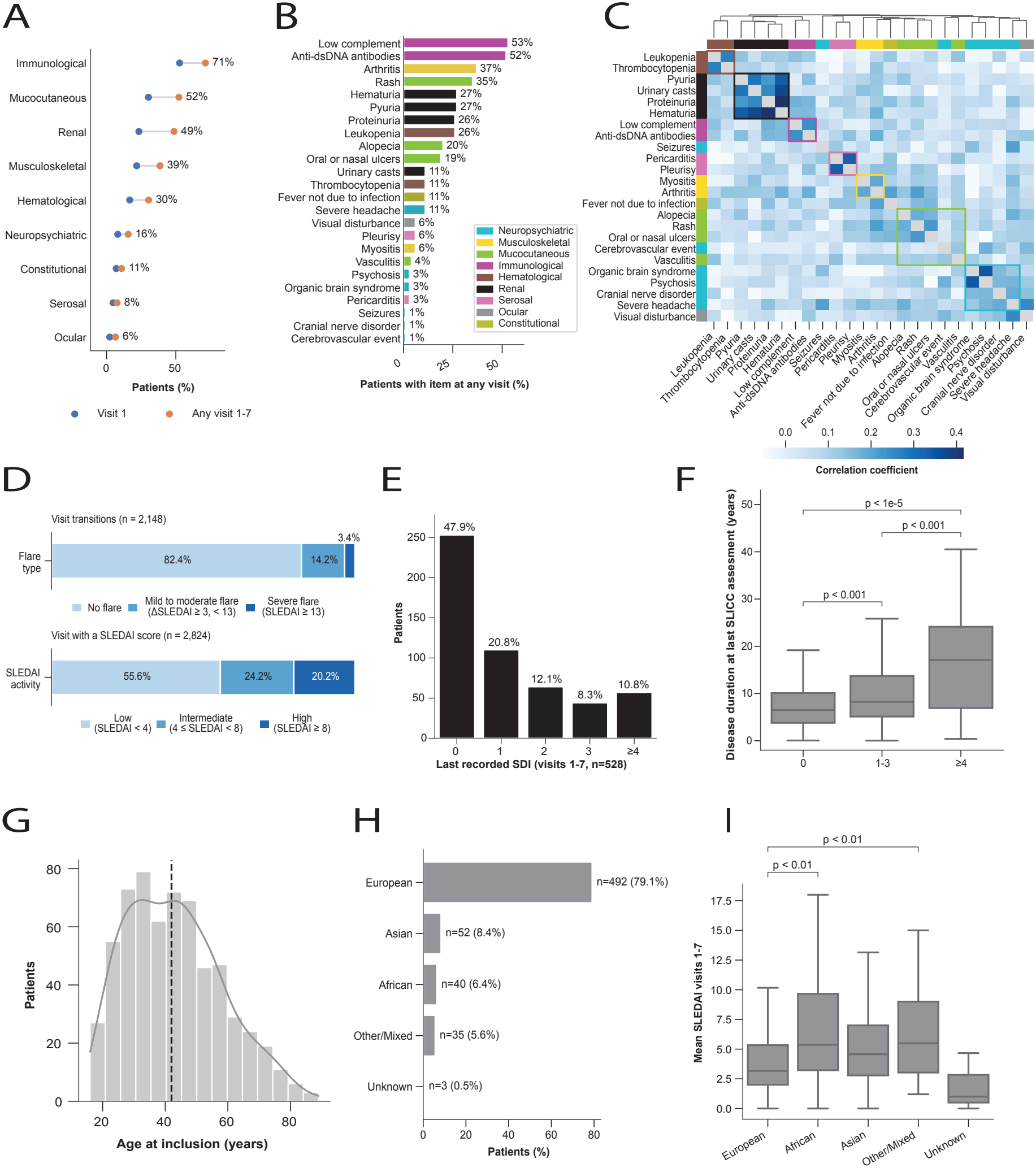
Organ manifestations, disease activity, damage, and demographics of the 622 analyzed patients. (**A**) Percentage of patients with at least one item of each SLEDAI organ domain present at inclusion and at any of visits 1–7. (**B**) Percentage of patients with each of the 24 SLEDAI items present at least once during visits 1–7; colors indicate the organ domain as in (A). (**C**) Pairwise correlation between the items (present at least once versus never), shown as a symmetric matrix. Rows and columns follow the hierarchical clustering of the correlation profiles, and the color strips indicate the organ domain as in (A). (**D**) Changes in SLEDAI between consecutive visits, classified as no flare, flare (increase of 3–12 points), or severe flare (SLEDAI of more than 12 points), and visits with a SLEDAI score, classified as inactive (< 4), intermediate (4–7), or active (≥ 8). (**E**) Last SDI recorded during visits 1–7 (n = 528 patients). (**F**) Disease duration at the last SDI assessment by SDI level group. (**G**) Age at inclusion; the dashed line marks the median; gray plot is the kernel density estimation. (**H**) Ancestry. (**I**) Mean SLEDAI over visits 1–7 by ancestry in patients with at least one score. In (F) and (I), boxes show the median and interquartile range (IQR), whiskers the ±1.5 × IQR range; p-values are from two-sided Mann–Whitney U tests with Holm correction. SDI, Systemic Lupus International Collaborating Clinics/American College of Rheumatology Damage Index; SLEDAI, Systemic Lupus Erythematosus Disease Activity Index.

younger than 50 years at inclusion than in older patients (5 versus 2; p < 0.05)^47^, and in patients who were smokers at follow-up than in non-smokers (4.0 versus 3.1; p < 0.01)^48^ (**Figure S2A–C**).

In all these respects, the analyzed patients reproduce the organ involvement, damage accrual, and demographic associations reported for SLE cohorts^45–49^.

### A longitudinal autoencoder with consensus clustering identifies five trajectory clusters

After harmonization of the continuous features (**Methods, Figure S3, and Table S1**), we trained a longitudinal autoencoder with a gated recurrent unit^50^ encoder (GRU-AE), inspired by recent longitudinal subtyping models^33–35^, on the 559 training patients (**Figure 3A, steps i and ii**). The model compressed each patient’s visits 1–7, described by 113 input features (125 with the one-hot encoding), into per-visit embeddings in a 38-dimensional latent space; a decoder reconstructed 57 (including one-hot encoding categories) pre-selected per-visit features and an auxiliary classification head predicted the nine SLEDAI-defined organ domains (**Figure 3A, steps iii and iv; Methods**). Five-fold cross-validation yielded five models trained on slightly different data. The validation sets were used for early stopping and hyperparameter optimization (**Methods**). For each model, a patient’s per-visit embeddings, in visit order, formed a trajectory, and the trajectories were clustered by k-means with DTW ^51^. The five clusterings were combined by consensus clustering of their co-association matrix, the proportion of models that placed two patients in the same cluster (**Figure 3A; Methods**).

**Figure 3.**
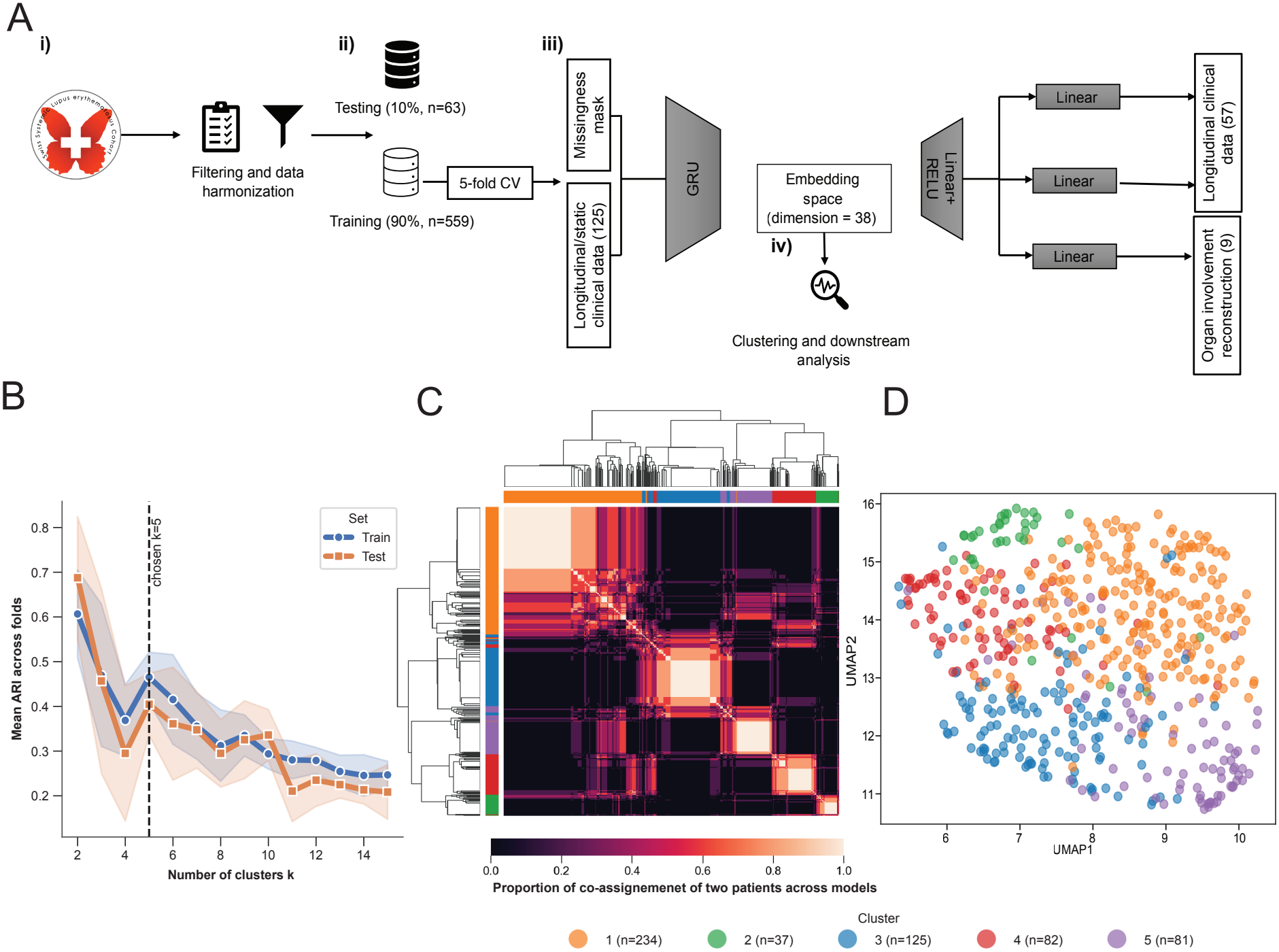
Longitudinal autoencoder and consensus clustering of disease trajectories. (A) Analysis workflow. (i) Filtering and harmonization of the registry data. (ii) Split of the 622 patients into training (n = 559) and held-out (n = 63) patients, stratified by number of visits, with five-fold cross-validation in the training patients. (iii) Gated recurrent unit autoencoder (GRU-AE): the encoder receives 113 features of visits 1–7 (125 after one-hot encoding) with a missingness mask and returns a 38-dimensional embedding per visit; the decoder reconstructs 45 per-visit features (57 after one-hot encoding), and an auxiliary head predicts the nine SLEDAI organ domains. (iv) The per-visit embeddings of a patient form a trajectory; the trajectories are clustered. (B) Agreement between the five cross-validation models for 2–15 clusters: mean pairwise adjusted Rand index (ARI) in training and held-out patients; bands show the standard deviation; the dashed line marks the chosen number of clusters. (C) Co-association matrix of the 559 training patients: proportion of the five models that placed two patients in the same cluster. Color bars give the consensus cluster; rows and columns are ordered by hierarchical clustering of patient profiles. (D) Uniform manifold approximation and projection (UMAP) of training set per-patient embeddings, colored by the consensus cluster of the patient. SLEDAI: Systemic Lupus Erythematosus Activity Index

Agreement between the five cross-validation models, measured by the mean pairwise adjusted Rand index (ARI), was highest for two clusters (0.61 in the training and 0.69 in the held-out patients) and showed a second, local maximum at five clusters (0.47 in the training and 0.4 in the held-out patients) (**Figure 3B**). The inertia decreased smoothly with the number of clusters and did not point to a particular number (**Figure S4A**). We chose five clusters, the largest number with a local maximum of agreement, cluster granularity, and clinical assessment (**Figure S4B**). In every cluster, the co-association matrix showed a core of patients whom all five models placed together (**Figure 3C**); the mean co-association within a cluster was 0.74–0.77 for clusters 2–5 and 0.64 for cluster 1, the largest cluster, and at most 0.13 between clusters (**Figure S4C**).

The precursors of final clusters 1 and 3 were present when assuming only three clusters exist onward; the group that became final cluster 5 separated when assuming there are four clusters, and final clusters 2 and 4 separated from each other at the last step when assuming that there are five clusters (**Figure S4D**). Held-out patients were assigned by majority vote across models; their cluster proportions were comparable to those of the training set (**Table S2; Methods**). Chi-square test and Cramér’s V testing indicated high similarity between the two clustering proportions (χ²(4, N = 622) = 4.06, p =.398, Cramér’s V =.08). A Uniform Manifold Approximation and Projection for Dimension Reduction (UMAP) of the per-patient embeddings on the DTW distance matrix used for clustering on the first-fold model showed an overall uniform distribution of patients, showing a mild separation between clusters, consistent with SLE heterogeneity (**Figure 3D**). Patients in clusters 2 and 4 were closer to each other than to cluster 5, which was concentrated in the bottom right. The largest proportion of patients belonged to clusters 1 and 3, suggesting they are primary phenotypes in the SSCS cohort (**Figure S4B**).

During training, 20% of the observed values were withheld and had to be reconstructed by the model (**Methods**). In the held-out patients, the mean absolute error (MAE) for withheld continuous features was about 15% lower than with the mean of the training patients (0.56 versus 0.66), whereas withheld binary values were reconstructed comparably to the cohort mode (0.92 versus 0.91) (**Table S3**). We then evaluated the disease-course predictive ability of the embeddings for each of the five models, by training a simple k-nearest neighbors (KNN) regressor on the visit embeddings of each fold’s training set, to predict the future SLEDAI of each visit (**Figure S5A; Methods**). In the held-out set we computed the future SLEDAI for each of the five models and we compared predicted results across heuristics and classical machine learning models (**Methods**). The nearest-neighbor prediction using the GRU-AE embeddings had an MAE of ∼2.8 SLEDAI points, compared with ∼3.1 for the best baseline, an XGBoost^52^ model trained on mean aggregated visit prefixes, ∼3.2 for the cohort-wide mean, ∼3.3 for random embeddings, ∼3.5 for an XGBoost model trained on the previous visit, and ∼3.9 for carrying the previous SLEDAI forward (**Figure S5B**). The embeddings thus carry information about the subsequent course that goes beyond the current disease activity. The five clusters are characterized and named in the following section.

The autoencoder therefore compressed up to seven visits of routine data into embeddings that reconstructed withheld values, carried information on subsequent disease activity, and yielded five clusters that are reproducible across cross-validation models. We regard these clusters as trajectories of multi-year disease courses.

### Five trajectory clusters differ in organ manifestations, serological profile, and renal involvement

We named the five clusters by their clinical course over visits 1–7 in the 559 training patients: cluster 1, mild, serologically quiescent (MSQ; n = 234); cluster 2, chronic renal damage (CRD; n = 37); cluster 3, serologically active clinically quiescent-like (SACQ-like; n = 125); cluster 4, active renal (AR; n = 82); and cluster 5, serologically moderate extrarenal (MER; n = 81). Immunological involvement, that is, anti-dsDNA antibodies or low complement, was recorded at least once in all patients of the SACQ-like cluster, in 96% of AR and 78% of MER compared with 45% of MSQ; renal involvement was recorded in 91% of AR and 81% of CRD, compared with 42% of MSQ, 38% of SACQ-like, and 25% of MER (**Figure 4A and S6**). At the SLEDAI item level, low complement and anti-dsDNA antibodies were the most frequent items in SACQ-like, AR, and MER, proteinuria in CRD, and rash and arthritis in MSQ. In AR, proteinuria, hematuria, and pyuria were also frequent (68%, 63%, and 57%), whereas hematuria and pyuria were less frequent in CRD (27% and 38%) (**Figure 4B**). Mean SLEDAI at the first visit was highest in AR (13.6) and lowest in MSQ (4.3), with SACQ-like (6.7), MER (6.2), and CRD (7.5) in between; it declined in all clusters after inclusion and, from visit 3 onward, remained at about 5–7 in AR, 4 in SACQ-like and MER, and 2–3 in MSQ and CRD (**Figure 4C**). Flares occurred in 26% of visit-to-visit transitions in AR, including 9% severe flares, compared with 13–18% in the other clusters (**Figure 4D**). AR also had the largest share of visits with a SLEDAI of 8 or higher (43% versus 14–20%), and MSQ the largest share of visits with a SLEDAI below 4 (68%) (**Figure 4E**).

**Figure 4.**
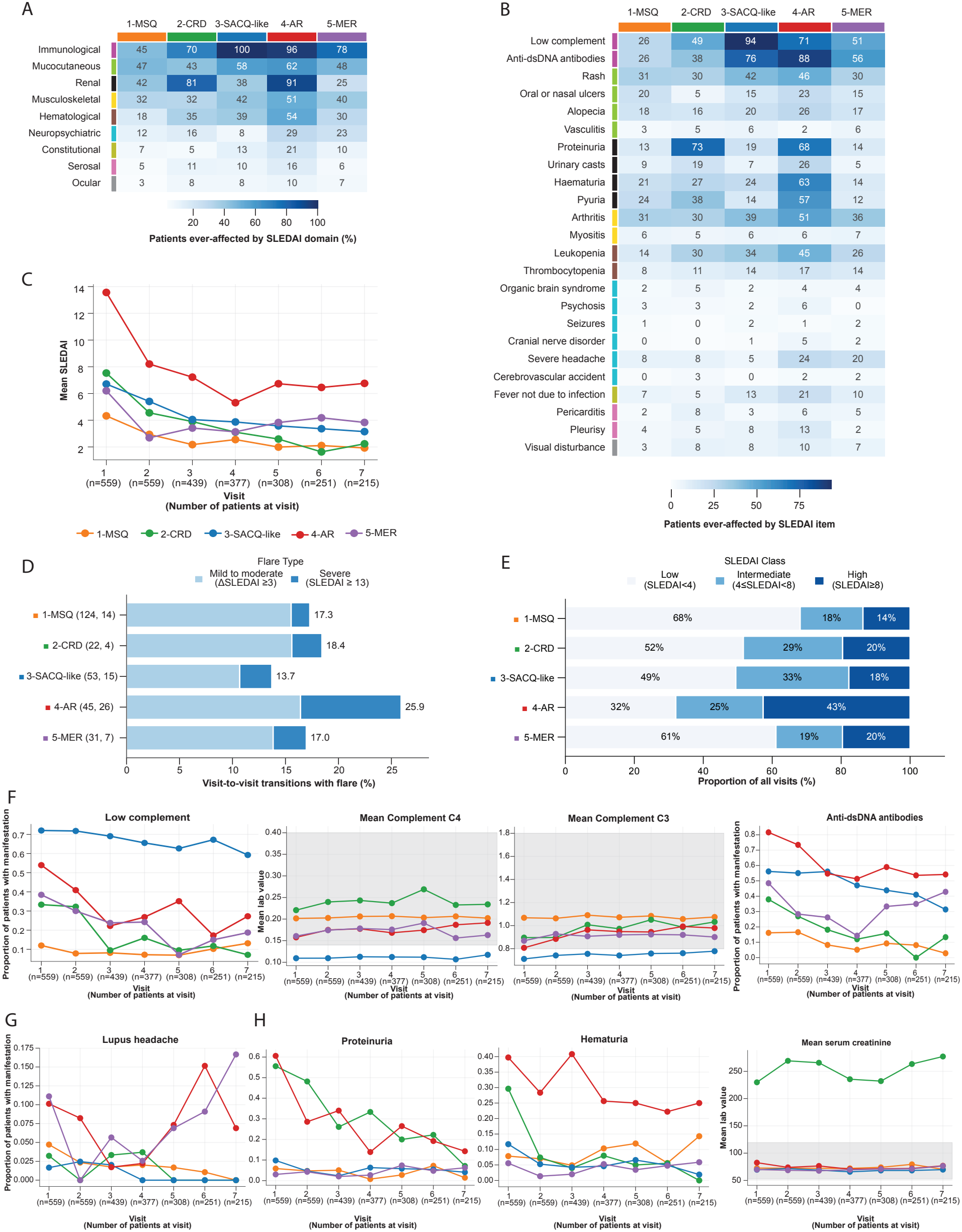
Organ involvement, disease activity, serology, and renal course of the five trajectory clusters. (**A**) Percentage of patients of each cluster with at least one item of the given SLEDAI organ domain present during visits 1–7. (**B**) Percentage of patients of each cluster with each SLEDAI item present at least once during visits 1–7; items are grouped by organ domain. (**C**) Mean SLEDAI per visit. (**D**) Percentage of visit-to-visit changes in SLEDAI classified as mild or moderate flare (increase of at least 3 points) or severe flare (such an increase to a score above 12). (**E**) Percentage of visits with a SLEDAI score classified as inactive (< 4), intermediate (4–7), or active (≥ 8). (**F**) Percentage of patients with the SLEDAI items low complement, mean serum, C3, C4, and anti-dsDNA antibodies, per visit. (**G**) Percentage of patients with the SLEDAI item lupus headache per visit. (**H**) Percentage of patients with the SLEDAI items proteinuria and hematuria, and mean serum creatinine, per visit. Data are from visits 1–7 of the 559 training patients. Gray bands in (F) and (H) mark the laboratory reference range. anti-dsDNA, anti-double-stranded DNA; SLEDAI, Systemic Lupus Erythematosus Disease Activity Index. Clusters: MSQ, mild, serologically quiescent; CRD, chronic renal damage; SACQ-like, serologically active clinically quiescent-like; AR, active renal; MER, serologically moderate extrarenal.

The SACQ-like cluster was characterized by persistently low complement: low complement was recorded in 59–72% of its patients at every visit, more than in any other cluster, with a mean C3 of about 0.75 g/L and a mean C4 of about 0.11 g/L throughout, whereas anti-dsDNA antibodies were present in 56% at inclusion and in 31% at visit 7 (**Figure 4F and S7**). AR was dominated by anti-dsDNA antibodies (82% at inclusion, 54% at visit 7), with low complement in about half of the patients at inclusion. In MER, anti-dsDNA antibodies were recorded in 14–52% of patients per visit. In MSQ, anti-dsDNA antibodies and low complement were each recorded in at most 16% of patients at any visit, and mean C3 was the highest and C4 the second highest of all clusters (**Figure 4F and S7**). Unlike SACQ SLE as defined in the literature^20,21,53^, which requires at least two years without clinical activity and without glucocorticoids or immunosuppressants, patients of the SACQ-like cluster were not free of clinical manifestations: mucocutaneous involvement was recorded in 58% and musculoskeletal involvement in 42% over visits 1–7 (**Figure 4A**), most often as rash and arthritis (**Figure 4B**). Neuropsychiatric involvement was most frequent in MER and AR: it was recorded in 15% of the patients of both clusters at inclusion and, at later visits, in 13–17% of MER and 4–21% of AR, whereas it remained at or below 7% in the other clusters (**Figure S6**). At inclusion, most of it was lupus headache (11% in MER and 10% in AR) (**Figure 4G**). The two renal clusters AR and CRD had similar renal involvement at inclusion (67–68%) but diverged thereafter: it persisted in 40–60% of AR patients per visit and declined to 13% in CRD by visit 7 (**Figure S6**). In AR, hematuria was recorded in 22–41% of patients per visit, while mean serum creatinine remained within the reference range; in CRD, mean serum creatinine remained at about 230–277 µmol/L, roughly three times the level of the other clusters (**Figure 4H**). CRD thus represents established renal damage with declining activity; its separation from AR, which appeared only in the five-cluster solution (**Figure S4D)**, distinguishes two renal courses that were merged in the solutions with fewer clusters. Mean erythrocyte sedimentation rate (ESR) was highest in AR and CRD (41 mm/h at inclusion) and elevated in MER (29 mm/h), compared with 15 and 18 mm/h in SACQ-like and MSQ (**Figure S7**). In AR, ESR correlated inversely with hemoglobin across visits (Spearman ρ = −0.38; p < 0.001; n = 285 visits), suggesting that anemia potential from persistent hematuria was also a contributor to the high ESR of this cluster^54^.

To follow individual patients over time, we assigned each visit to its dominant state, defined as the most severe SLEDAI domain involved at that visit, or to “no involvement” when no item was recorded or was absent (**Methods**), and traced the transitions between consecutive visits in the 215 patients with all seven visits (**Figure S8**). In MSQ, “no involvement” was the largest state at every visit and grew over time, with the remaining visits spread over mucocutaneous, renal, and immunological states (**Figure S8A**). In CRD, renal state and “no involvement” were similarly frequent at the first two visits, after which “no involvement” became the dominant state (**Figure S8B**). In SACQ-like, the immunological state was the largest at every visit, and most transitions ran between this state and “no involvement” (**Figure S8C**). In AR, the renal state dominated throughout, fed by patients moving in from mucocutaneous and immunological states, and visits without involvement became more frequent only at later visits (**Figure S8D**). MER showed no dominant state: patients moved between mucocutaneous, immunological, neuropsychiatric, and “no involvement” states from visit to visit (**Figure S8E**).

Together, the five clusters describe distinct multi-year courses rather than single manifestations: low activity in MSQ, established renal damage with declining activity in CRD, persistent complement consumption with mild clinical activity in SACQ-like, persistently active renal and serological disease in AR, and fluctuating extrarenal disease with moderate serological activity in MER.

### The clusters differ in ancestry, damage, and renal histology and are reproduced in held-out test-set patients and at later visits

We next examined characteristics that were not among the input features of the model: ancestry, organ damage, renal histology, and treatment (**Table S1**). Ancestry differed slightly between the clusters. Patients of African and of Asian ancestry accounted for 15% and 16% of AR, compared with 6% and 8% of all training patients, whereas MSQ was predominantly of European ancestry (89% versus 80%). The differences for African ancestry in AR and for European ancestry in MSQ were significant (Fisher’s exact test with Holm correction, p < 0.05 and p < 0.001) (**Figure 5A**). Organ damage at the last recorded assessment was highest in CRD (median SDI 3.5; p < 0.001 against each of the other clusters), intermediate in MSQ and AR (median 1), and lowest in SACQ-like and MER (median 0) (**Figure 5B**). Because disease duration, with which damage accrues, also differed between the clusters (mean at inclusion from 4 years in SACQ-like to 12 years in CRD) (**Figure S7**), we computed the likelihood ratio test, to evaluate if a disease duration model alone can predict the SDI score as well as a model using cluster and disease duration^55^. Cluster significantly improved model fit to the SDI score compared with the disease duration-only model (likelihood ratio = 45.94, p < 1 × 10^−5^, df = 4) (**Methods**). Biopsy-proven lupus nephritis was recorded in 41% of AR (34 of 82) and 32% of CRD (12 of 37) patients, compared with 14% of SACQ-like (18 of 125), 11% of MER (9 of 81), and 6% of MSQ (13 of 234) (**Figure 5C**). Class IV lupus nephritis, alone or combined with class V, was the most frequent class in AR, CRD, and MER (23%, 16%, and 9%), class III in SACQ-like (6%), and class I or II in MSQ (2%) (**Figure 5C**).

**Figure 5.**
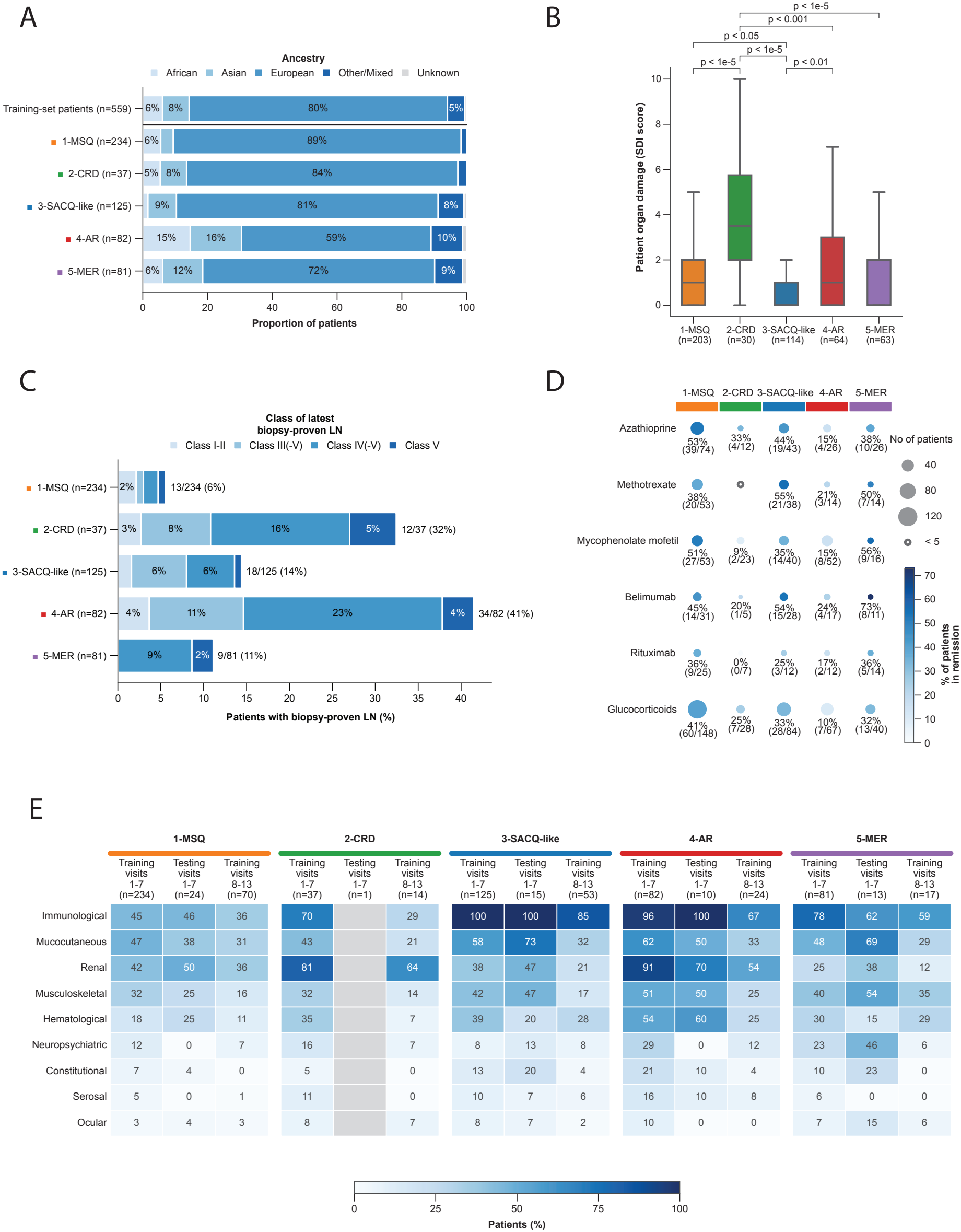
Ancestry, organ damage, renal histology, and treatment of the five trajectory clusters, and their profiles in held-out patients and at later visits. (**A**) Ancestry of the 559 training patients and of the individual clusters. (**B**) Last SDI recorded, by cluster, in the 474 training patients with an SDI. Boxes show the median and interquartile range (IQR), whiskers the ±1.5 × IQR range. p-values are from two-sided Mann–Whitney U tests with Holm correction; only p-values below 0.05 are shown. (**C**) Class of the last biopsy-proven lupus nephritis in the 86 training patients with a biopsy. Classes III and IV include combinations with class V; numbers in parentheses are patients. (**D**) Remission by treatment and cluster. Dot size gives the number of patients who received the treatment at one or more of visits 1–7; color gives the percentage of these patients in remission by a relaxed DORIS definition in more than 50% of administrations (clinical SLEDAI of 0, physician global assessment of 1 or lower, and prednisone of 5 mg per day or less). (**E**) Percentage of patients with at least one item of each SLEDAI organ domain present, by cluster: training patients over visits 1–7, held-out patients over visits 1–7, and training patients with at least eight visits over visits 8–13. Gray cells: no percentages are given for the one held-out patient of the CRD cluster. DORIS, Definitions of Remission in SLE; SDI, Systemic Lupus International Collaborating Clinics/American College of Rheumatology Damage Index; SLE, systemic lupus erythematosus; SLEDAI, SLE Disease Activity Index.

Treatment exposure followed the clinical profile of the clusters: mycophenolate mofetil had been given to 62–63% and glucocorticoids to 76–82% of AR and CRD patients, compared with 20–32% and 49–67% in the other clusters. We then compared, treatment by treatment, how often treated patients reached remission by a relaxed version of the Definitions of Remission in SLE (DORIS)^6^ (**Methods**). Belimumab was the treatment with the highest proportion of administered patients in remission in three of the five clusters: MER (8 of 11; 73%), followed by SACQ-like (15 of 28; 54%), and AR (4 of 17; 24%). In MSQ, remission was about equally frequent under belimumab (14 of 31; 45%), azathioprine (39 of 74; 53%), and mycophenolate mofetil (27 of 53; 51%). These observations suggest that the clusters may differ in their response to treatment, especially to belimumab in patients with extrarenal disease (**Figure 5D**).

Finally, we asked whether the cluster profiles were reproduced in patients and at visits that the model had not seen: the 63 held-out patients and visits 8–13 of the 178 training patients with at least eight visits (**Figure 5E; Methods**). Their cluster profiles resembled those of the training patients over visits 1–7 (**Figure 5E**). As in the training patients, immunological involvement was most frequent in SACQ-like and AR (both 100% of testing visits) and least frequent in MSQ (46%), and renal involvement most frequent in AR (70%) and least frequent in MER (38%). Neuropsychiatric involvement was most frequent in MER (46% versus 0–13% in the other clusters). CRD, which comprised 7% of the training patients, could not be compared because only one held-out patient was assigned to it. The same pattern was seen, at lower frequencies, at visits 8–13 of the 178 training patients with at least eight visits: immunological involvement remained most frequent in SACQ-like (85%) and AR (67%), and renal involvement in CRD (64%) and AR (54%). Neuropsychiatric involvement, however, was no longer more frequent in MER than in the other clusters (6% versus 7–12%). The lower frequencies at these visits are expected, because disease activity was highest at inclusion (**Figure 4C**) and due to treatment accumulation.

Although the center was not an input feature, cluster membership was associated with the center (χ²(36, N = 622) = 202, p <0.001, Cramér’s V = 0.285)). This reflects expected differences in case mix between centers, for example in the frequency of renal involvement in patients receiving primary care at a nephrology center.

Characteristics that the model had not seen, namely ancestry, accrued damage, renal histology, and treatment outcomes, thus differed between the clusters in the direction expected from their clinical courses, and the serological and renal profiles of the clusters were reproduced in held-out patients and at later visits. The clusters therefore capture clinically meaningful differences beyond the features that define them, with the data suggesting potential differences in treatment response, especially concerning belimumab treatment.

### Clinical and laboratory features at the first visit indicate the trajectory cluster

To test whether the trajectory cluster of a patient can be recognized at the first visit, we trained a gradient-boosted decision tree classifier (XGBoost) on the features recorded at the first visit, with the consensus cluster as label (**Methods**). The classifier was trained on all 125 features and the SLEDAI score of the training patients (n = 559). We then evaluated the model in the held-out patients (n = 63), of whom it assigned 57% (36 of 63) to the correct cluster, compared with a naïve prediction which patients to the majority cluster of the training set(38%). We then examined, in the training patients, the seven features per cluster that contributed most to the classification according to their Shapley additive explanations (SHAP) values^56^ (**Figure 6 and Table S4**).

**Figure 6.**
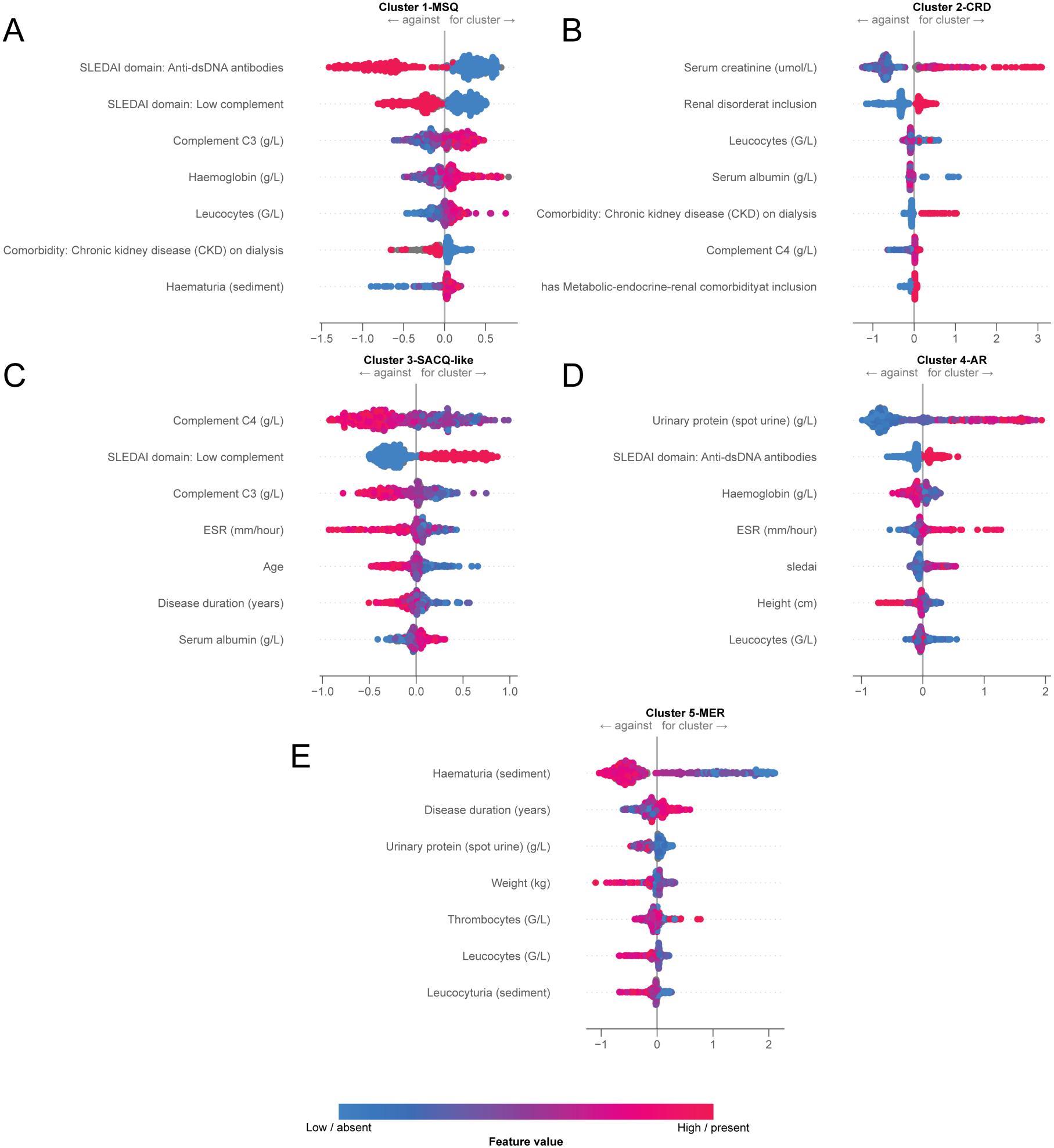
Features at the first visit that indicate the trajectory cluster. (**A–E**) SHAP values of the seven features with the largest mean absolute SHAP value for MSQ (A), CRD (B), SACQ-like (C), AR (D), and MER (E), from a gradient-boosted tree classifier (XGBoost) trained on the first-visit features of the 559 training patients with the cluster as label. Each point is one training patient. Its position gives the contribution of the feature to the prediction of the cluster (positive values favor the cluster), and its color the value of the feature. Features are ordered by mean absolute SHAP value. CKD, chronic kidney disease; ESR, erythrocyte sedimentation rate. SHAP, Shapley additive explanations.

MSQ was indicated by the absence of the SLEDAI items anti-dsDNA antibodies and low complement, and by higher C3, hemoglobin, and leukocyte values, in line with serological quiescence and preserved blood counts (**Figure 6A and S9**). CRD was indicated mainly by a high serum creatinine (median 151.5 at the first visit, compared with 66–71 µmol/L in the other clusters; **Figure S9**), together with a renal disorder and chronic kidney disease on dialysis recorded at inclusion, lower leukocyte counts, and lower serum albumin, indicating that kidney damage was already established at the first visit (**Figure 6B**). SACQ-like was indicated by low C4 and C3 concentrations (median C4 0.1, compared with 0.12–0.19 g/L in the other clusters; **Figure S9**) and the SLEDAI item low complement, together with a lower ESR, younger age, shorter disease duration, and higher serum albumin (**Figure 6C**). AR was indicated mainly by a high urinary protein concentration (median 0.65 g/L, compared with 0.47 g/L in CRD and 0.06–0.09 g/L in the other clusters; **Figure S9**), together with the SLEDAI item anti-dsDNA antibodies, lower hemoglobin, a higher ESR, and a higher SLEDAI score (**Figure 6D and S9**). MER was indicated mainly by a low erythrocyte count in the urinary sediment, together with a longer disease duration, lower urinary protein, and a lower body weight (**Figure 6E**).

Routine clinical and laboratory values at the first visit thus identified the trajectory cluster in 57% of the held-out patients, and the features on which the classifier relied matched the serological and renal profiles that characterize the clusters over visits 1–7. The first visit therefore already carries part of the information that defines the trajectory clusters, a prerequisite for using the clusters prospectively in a clinical setting.

### SACQ-like and AR share expanded CXCR5^-^PD-1hi Th cells but differ in B cell and Treg cell profiles

To explore whether the trajectory clusters differ in their circulating immune cells, we performed spectral flow cytometry on peripheral blood mononuclear cells (PBMCs) of 21 patients from three clusters, MSQ (n = 4), SACQ-like (n = 10), and AR (n = 7), and of 27 healthy controls. Samples from MER and CRD were available from fewer than three patients each, so these clusters were not analyzed. We gated B cells and CD4^+^ T cells manually (**Figure S10**), identified the subpopulations within each compartment by unsupervised clustering, and annotated them by their marker expression (**Figure 7A, 7D, and S11A–F; Methods**).

**Figure 7.**
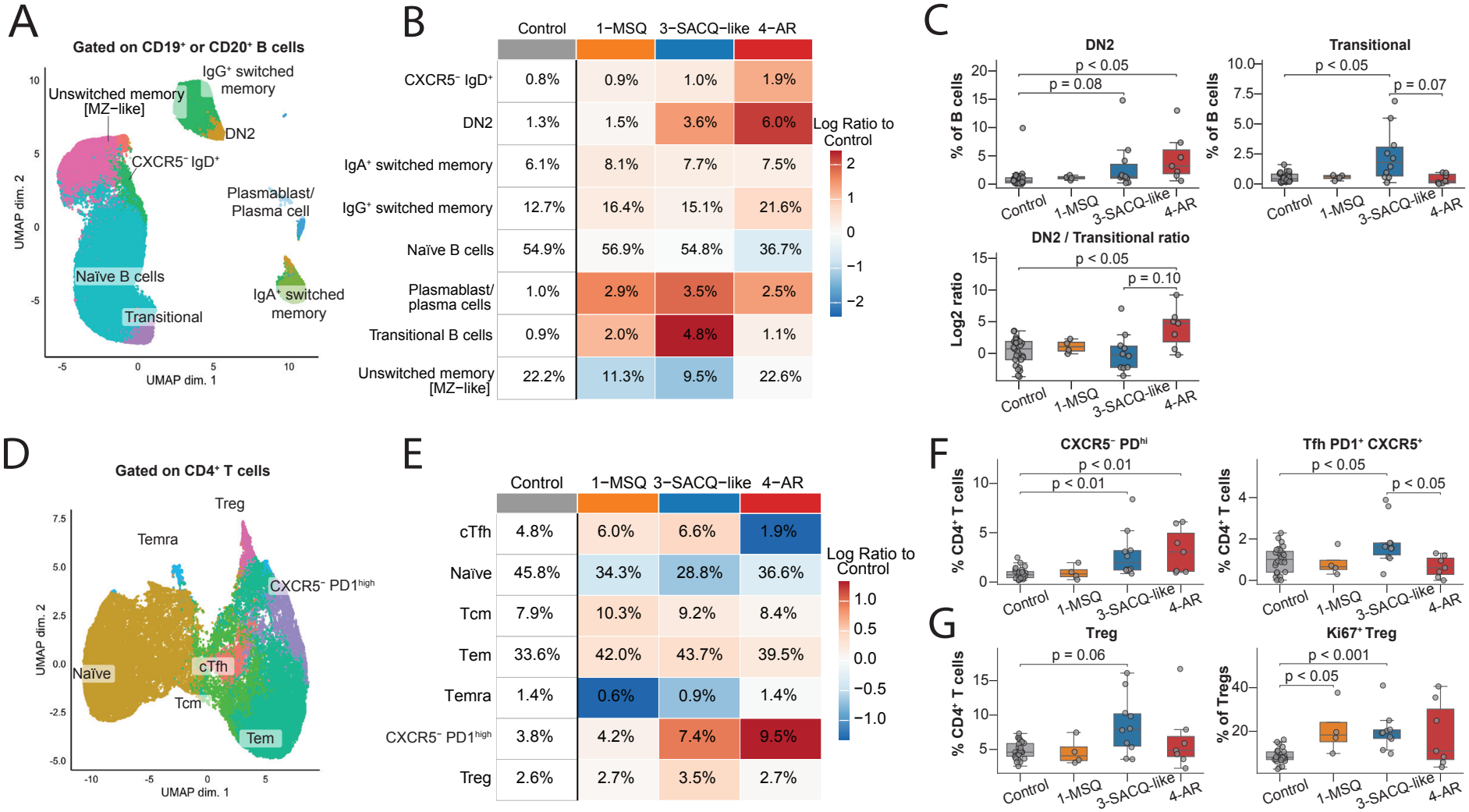
Circulating B cells and CD4^+^ T cells in three trajectory clusters. (**A**) UMAP of manually gated B cells, colored by the eight populations identified by unsupervised clustering. (**B**) Mean frequency of each B cell population, as a percentage of B cells, in controls and in each cluster (numbers). The color gives the log_2_ ratio to the mean of the controls. (**C**) Frequencies of manually gated DN2 B cells (IgD^-^CD27^-^CD21^-^CD11c^+^) and transitional B cells (IgD^+^CD27^-^CD24^hi^CD38^hi^), as a percentage of B cells, and the log_2_ of their ratio. (**D**) UMAP of manually gated CD4^+^ T cells, colored by the seven populations identified by unsupervised clustering. (**E**) Mean frequency of each CD4^+^ T cell population, as a percentage of CD4^+^ T cells, shown as in (B). (**F**) Frequencies of manually gated CXCR5^-^PD-1^hi^ Th cells and cTfh cells (CXCR5^+^PD-1^+^), as a percentage of CD4^+^ T cells. (**G**) Frequency of manually gated Treg cells (CD127^low^FOXP3^hi^), as a percentage of CD4^+^ T cells, and percentage of Ki-67^+^ cells among Treg cells. cTfh, circulating T follicular helper; DN2, double-negative 2; MZ, marginal zone; Tcm, central memory T; Tem, effector memory T; Temra, effector memory T re-expressing CD45RA; Th, T helper; Treg, regulatory T; UMAP, uniform manifold approximation and projection.

Among B cells, we distinguished eight populations, representing the major B cell subsets (**Figure 7A**). Compared with controls, plasmablasts were more frequent in all three clusters (2.5–3.5% versus 1.0% of B cells), and unswitched memory (marginal zone-like) B cells were less frequent in MSQ and SACQ-like (11.3% and 9.5% versus 22.2%) but not in AR (22.6%) (**Figure 7B**).

Double-negative 2 (DN2) B cells were most frequent in AR (6.0% versus 1.3% in controls), and transitional B cells in SACQ-like (4.8% versus 0.9%). Manual gating confirmed these two differences: DN2 B cells (IgD^-^CD27^-^CD21^-^CD11c^+^) were increased in AR compared with controls (median 3.2% versus 0.5%; p < 0.05, permutation p < 0.01), and transitional B cells (IgD^+^CD27^-^CD24^hi^CD38^hi^) were increased in SACQ-like (median 1.8% versus 0.4%; p < 0.05, permutation p < 0.05) (**Figure 7C**). Consequently, the ratio of DN2 to transitional B cells was high in AR (median 4.7 versus 0.7 in controls; p < 0.05, permutation p < 0.05), whereas it was close to that of controls in MSQ and SACQ-like (medians -0.3–1).

Among CD4^+^ T cells, we distinguished seven populations (**Figure 7D and S11D–F**). Naïve CD4^+^ T cells were less frequent in all three clusters than in controls (28.8–36.6% versus 45.8%), and effector memory cells were more frequent (39.5–43.7% versus 33.6%) (**Figure 7E**). CXCR5^-^PD-1^hi^ T helper (Th) cells were about twice as frequent in SACQ-like and 2.5 times as frequent in AR as in controls (7.4% and 9.5% versus 3.8%), whereas circulating T follicular helper (cTfh) cells were less frequent in AR (1.9% versus 4.8% in controls). Manual gating confirmed the increase in CXCR5^-^PD-1^hi^ Th cells in SACQ-like (median 2% versus 0.7% in controls, p < 0.01, permutation p < 0.01, Methods) and in AR (median 3%, p < 0.01, permutation p < 0.01) (**Figure 7F**). Manually gated cTfh cells (CXCR5^+^PD-1^+^) were more frequent in SACQ-like than in controls and in AR (median 1.59% versus 1% and 0.6%; p < 0.05, permutation p < 0.05 for each comparison).

Regulatory T (Treg) cells (CD127^low^FOXP3^hi^) tended to be more frequent in SACQ-like than in controls (median 7.9% versus 4.6% of CD4^+^ T cells; p = 0.065, permutation p < 0.05). Further supporting this tendency, a larger proportion of Treg cells was proliferating in SACQ-like (median 19% versus 8% in controls; p < 0.001, permutation p < 0.01), whereas this proportion did not differ significantly from controls in AR (11%) (**Figure 7G**). In SACQ-like, Treg cells expressed more FOXP3 than those in AR, and Treg cells in AR expressed less CD25 than in controls (**Figure S11G**).

In this exploratory analysis, the cellular changes were in line with the clinical course of the three clusters. In the MSQ patients, apart from a larger proportion of proliferating Treg cells, none of the manually gated populations differed significantly from controls, which is compatible with their mild, serologically quiescent course. Both serologically active clusters had more CXCR5^-^PD-1^hi^ Th cells, a population that increases with disease activity^57,58^. Compared with controls, DN2 B cells, which predominate in patients with active disease and nephritis^59^, were significantly increased only in AR. Transitional B cells, which are suggested to include regulatory B cells^60^, and cTfh cells were increased only in SACQ-like. Proliferating Treg cells were increased in MSQ and SACQ-like, the two clusters with a mild clinical course, whereas Treg cells in AR expressed less CD25, a feature of IL-2 deficiency in SLE^61^.

## Discussion

In a national multicenter cohort, a longitudinal autoencoder trained on routine clinical and laboratory data grouped patients with SLE into five trajectory clusters: mild, serologically quiescent (MSQ); chronic renal damage (CRD); serologically active clinically quiescent-like (SACQ-like); active renal (AR); serologically moderate extrarenal (MER;), whose serological and renal profiles were also seen in held-out patients and at later visits. We interpret the clusters as longitudinal disease courses, which are already indicated at the first cohort visit. Earlier longitudinal analyses in SLE followed few prespecified measures^29,30^ or laboratory values without clinical items^32^. Here, the items of the SLEDAI and the laboratory values of each visit were followed together. With no course pattern defined in advance, two primary distinctions appeared that persisted in time: between serological and clinical activity, and between renal activity and renal damage.

Four of the five clusters describe clinically meaningful courses and one established damage. MSQ and AR resemble the mild group and the severe group with nephritis found in earlier cluster analyses that did not model the disease course, and CRD comprises patients whose renal damage was already established at inclusion. The fifth cluster, MER, combined moderate extrarenal activity with little renal involvement and little damage.

About one in five patients belonged to the third cluster, SACQ-like, marked by persistently low complement with mild clinical activity and little damage. This course largely resembles SACQ SLE, however not fulfilling the precise definition, which requires at least two years without clinical activity and without glucocorticoids or immunosuppressants^20^. Low complement with C3 and C4 consumption was its more persistent marker, whereas anti-dsDNA antibodies became less frequent. A precursor of the cluster was present from three clusters onward,. Similar to patients with strict SACQ^53^, the SACQ-like cluster accrued less damage than the other clusters MSQ, CRD, and AR.

The model also kept active renal disease apart from established renal damage without histological data. AR, in which patients of African ancestry were over-represented, combined persistent renal and serological activity with a mean serum creatinine within the reference range; CRD combined high serum creatinine with declining activity and the most damage. At inclusion, renal SLEDAI items were comparable in CRD as in AR; serum creatinine and the following visits distinguished the two. Blood immunophenotyping in lupus nephritis likewise set apart a group that appeared immunologically inactive but had chronic renal injury^62^.

In an exploratory analysis, we compared circulating B and T cells from 21 patients of three clusters with those of 27 healthy controls. Against these controls, DN2 B cells were more frequent in the AR patients, transitional B cells and cTfh cells in the SACQ-like patients, and CXCR5^-^PD-1^hi^ Th cells in both. DN2 B cells, precursors of antibody-secreting cells, are expanded in active disease and nephritis^59^, and in an earlier study from one of the cohort centers, CD21^-^CD27^-^ B cells correlated with clinical activity and were not increased in clinically inactive patients with serological activity^63^. CXCR5^-^PD-1^hi^ Th cells share the surface phenotype of T peripheral helper cells^64^, which correlate with disease activity^58^ and low complement^65^. In AR, DN2 B cells and CXCR5^-^PD-1^hi^ Th cells were expanded without an increase in cTfh cells, a pattern consistent with the extrafollicular pathway of B cell activation that is prominent in SLE^58,59^. Transitional B cells include cells with regulatory capacity, which is impaired in SLE^60^, and their expansion may also reflect type I interferon^66^ or B cell-activating factor (BAFF)^67^. If the regulatory capacity of transitional B cells^60^ is preserved in SACQ-like patients, their expansion could explain why clinical activity stays low in this cluster but not in AR, although CXCR5^-^PD-1^hi^ Th cells were expanded in both clusters and DN2 B cells were also numerically higher in SACQ-like.

Treg cells differed from those of controls as well. In MSQ and SACQ-like, the two clusters with a mild clinical course, a larger proportion of Treg cells was proliferating, as described in SLE^68^, and Treg cells of SACQ-like patients expressed more FOXP3 than those of AR patients. The suppressive function of Treg cells depends on the level of FOXP3 expression^69,70^, and in patients with active SLE, lower FOXP3 expression in Treg cells was accompanied by weaker suppression^71^. Higher FOXP3 expression is a feature of activated Treg cells^72^, and IL-2 increases both FOXP3 expression^73^ and the proliferation of human Treg cells^74,38^. In AR, in contrast, Treg cells expressed less CD25. Treg cells depend on IL-2^75^, and in SLE, low CD25 expression on Treg cells reflects IL-2 deficiency and is reversed by low-dose IL-2^61^. In this exploratory analysis, the Treg cell profile of AR thus raises the hypothesis that IL-2 availability is reduced in this cluster.

In this cohort, courses learned from routine visits differed in flare frequency and, also after accounting for disease duration, in organ damage, which makes the disease course a candidate for stratifying patients by their risk of flares and damage. A classifier trained on the first cohort visit assigned 57% of the 63 held-out patients to their trajectory cluster, compared with 38% when assigned at at biggest cluster, so the first visit already carries part of this information. Because the model uses only routinely collected variables with patients included years after diagnosis, the analysis can be repeated in other cohorts, ideally inception cohorts, to confirm the clusters and to compare immune cells between clusters. If the clusters are confirmed and can be assigned from the first few visits, the course could be tested as a stratification variable in trials, against the simple features that define it.

The study has limitations. First, the clusters were derived and assessed in one national cohort of mainly European ancestry. However, their serological and renal profiles were also seen in held-out patients and at later visits. Second, the associations of the clusters with flares and organ damage are descriptive. Flares and remission are computed from SLEDAI items that also informed the clusters, and organ damage, although it was not a model input and differed between clusters also after accounting for disease duration, is cumulative. Whether the clusters predict later flares and damage remains to be tested prospectively. Third, the clusters describe courses under routine care: patients enter the cohort at any time after diagnosis, so some clusters may represent stages of one course; cluster membership was associated with the study center, which may reflect differences in case mix; and treatment was not a model input, so the clusters describe courses under treatment.

In summary, we identified five trajectory clusters of SLE from the routine clinical and laboratory data of a national cohort. The clusters describe clinically meaningful disease courses, their serological and renal profiles were also seen in held-out patients and at later visits, and they differed in flares and organ damage. They separate serological from clinical activity and renal activity from renal damage, which a global activity score does not. This work lays the foundation for stratifying patients with SLE by their disease course, so that monitoring and treatment can be matched to the course a patient is likely to follow, with the aim of preventing flares and damage.

## Methods

### Cohort

Patients of this cohort were part of the Swiss SLE Cohort Study, a cohort comprising multiple hospitals across Switzerland, extracted in June 2024. We first kept only patients with SLE diagnosis (n = 889), we trimmed patients with only one visit available as they do not include a trajectory (n = 641) and removed patients with no ANA present at inclusion, leaving 622 longitudinal patient data records. Patients were diagnosed with SLE according to the ACR criteria^76,77^ (n = 594 after filtering) or suspected for SLE (n = 28 after filtering). Patients were followed up yearly or at flare occurrence, with clinical data according to SELENA-SLEDAI^78,79^ items, physician global assessment (PGA), demographic data, routine laboratory tests, and treatment information collected at each visit. Every 3 years the organ damage was assessed using the SDI^44^. Only at inclusion, extensive patient data are recorded, including ever-exhibited ACR inclusion criteria, symptoms related to SLE, autoantibody laboratory tests, and comorbidities. During visualization, visits that had at least one SLEDAI item missing but not all, were assumed to have the symptoms not present and the SLEDAI was calculated accordingly. This study was approved by the responsible cantonal ethics committees in Switzerland (BASEC ID 2017-01434 and 2016-01440). All participants gave written informed consent, and the study was conducted in accordance with the Declaration of Helsinki.

Selected variables are numeric and can be defined as static, collected once, and variable, recorded at each visit. For our analysis, we kept only features that were missing in at most 50% of patients or visits for static and variable features, respectively, amounting to 125 features (113 + one-hot encoding categories). Definitions of each value and the presence can be found in **Table S1**.

Categorical values were one-hot encoded. When no guidelines were provided by the SSCS cohort, values were harmonized using known laboratory value ranges and heuristics (**Table S1 and Figure S3**). Additionally, to prevent outlier bias, we performed log transformation of the data.

Items were grouped into nine organ domains using an adapted classification of the original SLEDAI definition^69^ and include:

- Mucocutaneous: Rash, Oral or nasal ulcers, Alopecia, Vasculitis
- Musculoskeletal: Arthritis, Myositis
- Neuropsychiatric: Organic brain syndrome, Psychosis, Seizure, Cranial nerve disorder, Severe headache, Cerebrovascular accident
- Immunological: Anti-dsDNA, Low complement
- Renal: Urinary casts, Proteinuria, Hematuria, Pyuria
- Hematological: Leukopenia, Thrombocytopenia
- Serosal: Pleurisy, Pericarditis
- Ocular: Visual disturbance
- Constitutional: Fever not due to infection

Mucocutaneous was changed to also include vasculitis as it includes manifestations such as gangrene and ulceration, which point to skin and mucosa involvement. Visual disturbance was grouped as a separate ocular domain, to investigate if retinal changes could be independent of neuropsychiatric manifestation.

### Model architecture

Our proposed model is a standard longitudinal autoencoder optimized to reconstruct longitudinal clinical data with robustness to missingness and multimodal inputs. It consists of a GRU^81^ encoder, which is a lightweight model to learn longitudinal dependencies in data. The encoder compresses the longitudinal input into embeddings per visit into a vector of (patientID, visits, latent space) which is given to the decoder. The decoder comprises a linear layer, followed by a rectified linear unit (ReLU) activation and three output heads: the continuous input prediction head, which reconstructs continuous values, the binary input prediction head, which produces logits of binary inputs, and the auxiliary organ classification head, which was trained to classify patients based on their symptoms into the nine defined organ domains. The organ classification head was produced so that the model can learn different organ domains, and group patients with similar organ manifestations throughout time. During training the model learns how to optimally reconstruct the longitudinal input data (see Training).

While the full selected feature space of 125 features was provided in **Table S1**, reconstruction was done on a subset of 57 preselected features which were variable across time points and related to disease state at time of visit, including all SLEDAI items, while the rest were used only to condition the encoder.

### Model training

#### Missing data

Our model was trained only on features that were present in at least 50% of the dataset. Missing values were zero-imputed and were ignored during loss computation, using a mask. We additionally randomly masked 20% of the existing values across features which we included in the training loss to ensure that the model can robustly handle missing values and train how to perform feature imputation and learn between-sequence dependencies. The missingness mask was also provided as a feature in the dataset, which was also not included in the reconstruction loss computation.

#### Training

We first split our dataset into training (90%, n = 559) and held-out (10%, n = 63) sets, stratified by sequence length. We performed five-fold cross-validation on the training set, where the dataset was further split into 80% training and 20% validation set which we further split to 50% early stopping and 50% validation. In each iteration, training data were used to train the model and early stopping set was used to prevent the model from overfitting. In the end, we produced five models. The validation set was then used for the hyperparameter optimization, with which we found the latent space, learning rate and weight decay using grid search to minimize the average loss across the five models on only the 20% withheldvalues and organ domain prediction. Hyperparameter optimization was done using the Optuna library^82^ and we selected a learning rate of 4.53 × 10^−4^, a latent space of 38, and a weight decay of 0.01. Data values where normalized using IQR normalization for further robustness to outliers.

To combat the bias of the model toward patients with fewer visits, each visit prefix was provided separately per patient. Each patient originally consisted of (*id*, *k*, *f*) where *k* is the number of visits and *f* is the features. We then expanded each patient into *k* separate inputs with progressive prefixes of (*id*, *1*, *f*), (*id, [1, 2], f)*,…,(*id*, [1,…,*k*], *f*). The training, test, and validation splits were done on the patient level and not the expanded dataset level to prevent data leakage.

The reconstruction loss was computed using binary cross-entropy for the binary and organ label prediction and the mean squared error for the continuous values prediction. The reconstruction loss was computed for only the existing and withheld values for the most SLE disease course relevant features, including SLEDAI symptoms and laboratory values and on the organ-domain prediction performance. Weight updates was done using the Adam optimization algorithm.

### Downstream analysis

Reconstruction was evaluated on the held-out set and the predictive efficacy on only the 20% withheld values. The naïve baseline was done using the training fold mean or mode for the continuous and binary values, respectively.

For the rest of the analysis, we embedded the per-visit embeddings of the full training set on each fold and on the held-out set. KNN prediction was performed by mapping the *k* closest neighbors embedding visits of the held-out set to the training set. The future visit SLEDAI was predicted as the mean future SLEDAI value of the k-nearest neighbors. The *k* was chosen using the validation set. XGBoost^52^ on the last visit used the full input feature space of the examined visit as a prediction and the XGBoost on the mean aggregated, per visit *n*, where it contains aggregates the prefix up *1:n* and uses it as a predictor. Cohort prediction was done on the cohort mean of each fold and the last SLEDAI prediction was performed only for visits where current and future SLEDAI were available.

### Clustering

To evaluate our downstream analysis, we extracted per-visit latent space embeddings per model, extracting five sets of visit embeddings from five models per visit. To perform longitudinal clustering, we aggregated those visits in an embedded disease trajectory and trained a DTW k-means model using the tslearn^83^ library for each fold. We then received five sets of clusters per k, one for each fold on the full training set. Number of clusters was done on ARI evaluation on the full training set, co-association matrix and on clinical annotation. To get one set of clustering labels that all models maximally agree on, we used consensus clustering. First, we computed a co-association matrix based on how often patients appeared in the same cluster across folds, we computed the distance matrix as 1 − co-association, and we applied hierarchical clustering with average linkage to combine all assignments and get a final set of clusters.

### Held-out patient clustering

Held-out patients were attributed to the consensus clusters of the training set. First we mapped them to theclustering tof each fold-model getting five sets of clusters. We computied a co-association matrix of test patients to the training set patients. Training patients with same cluster assignment to a held-out patient in three out of five folds or more were selected; the most voted consensus cluster among selected co-associated patientsbecame the held-out patient’s cluster. Comparison of cluster distributions between train and test sets was done using Chi-squared test.

### Severity and flares

Severities and flares were computed using the imputed SELENA-SLEDAI. Severities were computed at visit level and labeled as inactive if SLEDAI < 4, intermediate if < 8 and ≥ 4, and high if SLEDAI ≥ 8. Flares were computed adapted from the SFI^43^ using only the SLEDAI prerequisites, defined as mild to moderate when SLEDAI distance between visits is ≥ 3 and < 13 and severe flare if also SLEDAI is ≥ 13 at time of visit.

### Treatment

To compute the remission upon treatment administration, we adapted the DORIS remission criteria, where we assumed PGA ≤ 1, clinical SLEDAI = 0 (ignoring the scores of anti-dsDNA antibodies and low complement consumption), and daily glucocorticoids ≤ 5 mg. If more than 50% of visits with remission the patient had a treatment present (including also other treatments) the patients were counted toward that treatment, otherwise not.

### Follow-up investigation

For training patients with more than seven visits, we usedfollow-ups of visits 8 to 13 unseen by the model, annotated them with the patient’s clusters and investigated if the phenotypes persisted in time, using only the available SLEDAI items.

### Organ-domain transition

For the organ-domain transition, we used only patients with the maximum number of follow-ups, to show complete trajectories. Since a patient can have multiple organ-domain involvements at a time, we defined a severity hierarchy, where only the most severe organ domain is considered per person. The severity order is: Renal > Neuropsychiatric > Mucocutaneous > Musculoskeletal > Serosal > Immunological > Hematological > Ocular > Constitutional > No involvement. If no symptom was present or recorded, the patient was considered as no involvement.

### SDI/disease duration association

To investigate the role of disease duration in the organ damage enrichment across clusters, we fitted two nested negative binomial models:

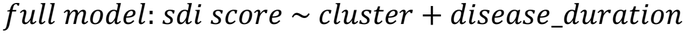

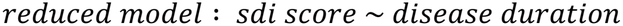

We performed a goodness-of-fit likelihood ratio test^55^. The null hypothesis was that adding the cluster as a predictor does not improve model fit more than just disease duration. We fit the models, retrieved the maximum log likelihood and computed the ratio as

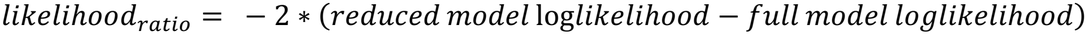

Under the null hypothesis, the ratio follows a chi-square distribution with degrees of freedom equal to the difference in degrees of freedom of the models.

### SHAP analysis

Interpretability was investigated using the SHAP analysis^56^. First we trained on all features of the first visit and including the SLEDAI, an XGBoost model^52^ to predict the multiple classes. We trained the model on the full training set and estimated the accuracy on the 63 held-out patients. Using the SHAP library^84^ with the XGBoost model, we created summary plots for the top seven features per cluster. For the tables, we got the top 10 most important features per cluster and visualized the contributions toward or against cluster prediction based on the SHAP value sign.

### Software

For the development of the autoencoder and the subsequent plots we used Python 3.12.8. The autoencoder development pipeline was done using the Pythae library^85^. Statistical analysis was done using two-sided Mann–Whitney U test with Holm adjustment and visualized with the statannotations library^86^. For the exploration of cell type population we used false discovery rate correction for the p-value adjustment. Pemutation-test p-value was computed using 10,000 permutations and Mann–Whitney U test with false discovery rate adjustement.

### Human samples

Human blood was collected into EDTA Vacutainer tubes (BD Biosciences) which was used with Ficoll-Paque gradient centrifugation for PBMC isolation. Isolated PBMCs were frozen in fetal calf serum (FCS, Gibco) containing 10% dimethyl sulfoxide (Sigma).

### Flow cytometry

Cells were thawed using prewarmed RPMI with 10% FCS and were plated in 96-well plates. Cells were first stained using Zombie UV viability dye and Fc block in phosphate-buffered saline (PBS) at 4 °C for 30 min, subsequently washed with FACS buffer (PBS with 2% FCS, 2 mM EDTA) and stained with surface staining for 30 min at 4 °C. Cells were washed with FACS buffer and stained using cytokine staining for 30 min at 37 °C. Cells were fixed and permeabilized using the Foxp3 / Transcription Factor Staining Buffer Set (eBioscience, Thermo Fisher Scientific) for 30 min at 4 °C, before intracellular staining in PermWash solution for 30 min at room temperature. Samples were acquired using Cytek Aurora and the SpectroFlo software. Manual gating of cell populations was performed using FlowJo (version 10.10.1) and R (version 4.5.2) for the unsupervised analysis. First we identified with manual gating B cell and CD4^+^ T cell populations (**Figure S10**), and extracted the compensated populations. During unsupervised analysis patient cell counts were randomly subsampled to 10,000 cells and patients with fewer cells were removed from the unsupervised analysis. In the unsupervised B cell analysis, the post-filtering group counts were 27, 4, 7, and 5 for controls, MSQ, SACQ-like, and AR, respectively. In the unsupervised T cell analysis, the post-filtering group counts were 25, 4, 10, and 5 for controls, MSQ, SACQ-like, and AR, respectively. Data were arcsinh-transformed with cofactor 6,000 and visualized using UMAP. Downstream clustering was performed using the CATALYST package (version 1.34.1) and FlowSOM clustering (version 2.18.0).

## Declaration of generative AI and AI-assisted technologies in the manuscript preparation process

During the preparation of this work, the authors used Large Language Models (Claude, Anthropic; ChatGPT, OpenAI) to assist with writing and reviewing code, and text editing. After using these tools/services, the author(s) reviewed and edited the content as needed and take(s) full responsibility for the content of the published article.

## Resource availability statement

Aggregated cohort and flow cytometry data supporting the findings of this study will be made available by the corresponding author upon reasonable request. Sharing of the cohort data is subject to approval by the SSCS. Code will be made available in a public repository space upon publication.

## Acknowledgments

This work was supported by a Young Talents in Clinical Research Project Grant from the Swiss Academy of Medical Sciences and the G. & J. Bangerter-Rhyner Foundation (YTCR 08/20; to M.E.R.),by a Filling the Gap grant from the Faculty of Medicine, University of Zurich (to M.E.R.), a UZH CanDoc Grant (FK-23-032 to D.P.C.) and a scholarship awarded by the Alexander S. Onassis Public Benefit Foundation (to E. K.).

We thank Onur Boyman for his generous support: The flow cytometry experiments were conceived, funded, and performed by his laboratory, and the project benefited throughout from the resources and environment of his laboratory.

We thank Michael Krauthammer for helpful discussions on the development of the deep learning model and presentation of the data. We thank Uyen Huynh-Do for clinical data collection for the SSCS cohort from the University Hospital Bern. We also thank Tim Dürrenberger for the contribution and input on experimental design of flow cytometry experiments.

## Declaration of interests

M.R. holds a patent on improved IL-2 formulations and is a shareholder of Seito Biologics AG, which develops improved IL-2 immunotherapies for autoimmune diseases. This project was conducted independently of this entity. The other authors declare that they have no competing interests related to this manuscript.

## Supplementary figures

**Figure S1.**
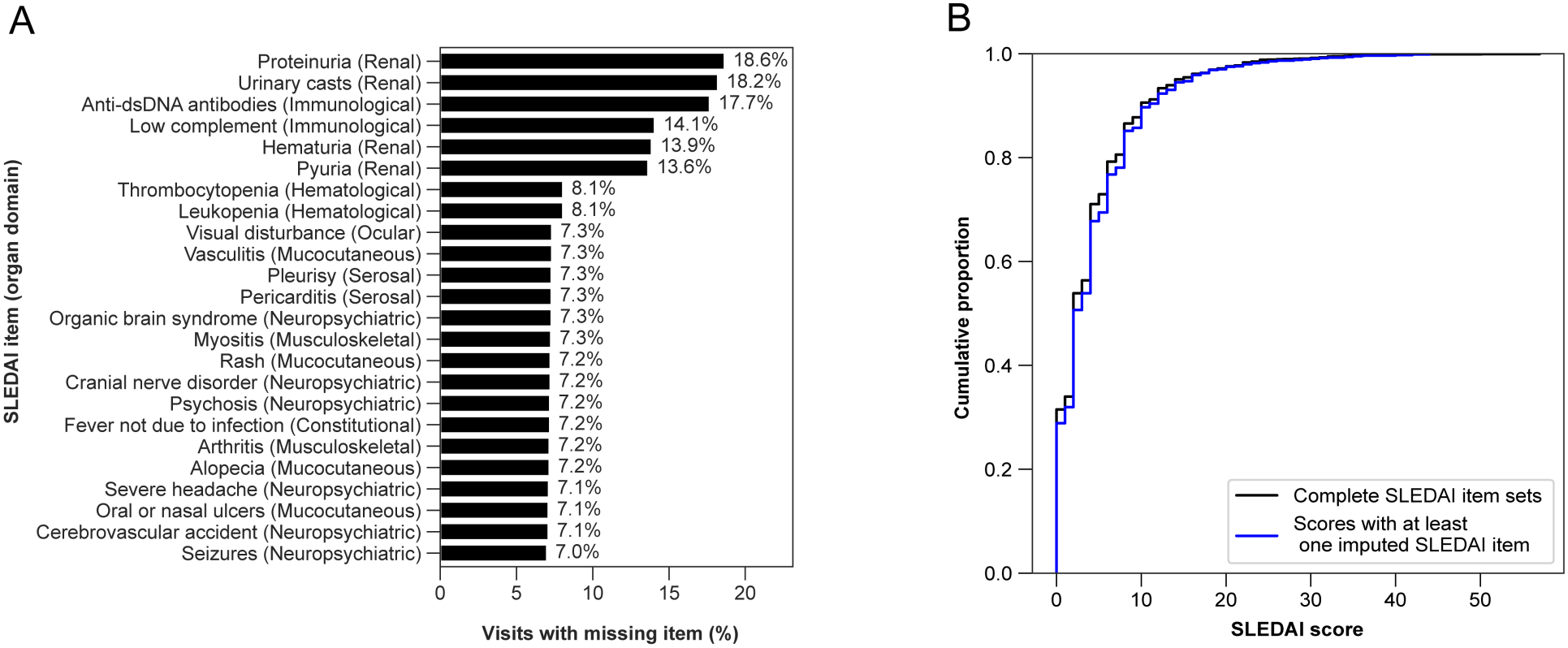
Missingness of SLEDAI items and effect of scoring missing items as absent. (**A**) Percentage of the modeled visits (visits 1–7 of the 622 patients) in which each of the 24 SLEDAI items was not recorded, sorted by missingness; the organ domain of each item is given in brackets. (**B**) Cumulative proportion of the SLEDAI for visits with all 24 items recorded (n = 1,989) and visits with at least one item scored as absent (n = 835); visits without any recorded item were excluded. Two-sample Kolmogorov–Smirnov test, p > 0.05. SLEDAI, Systemic Lupus Erythematosus Disease Activity Index

**Figure S2.**
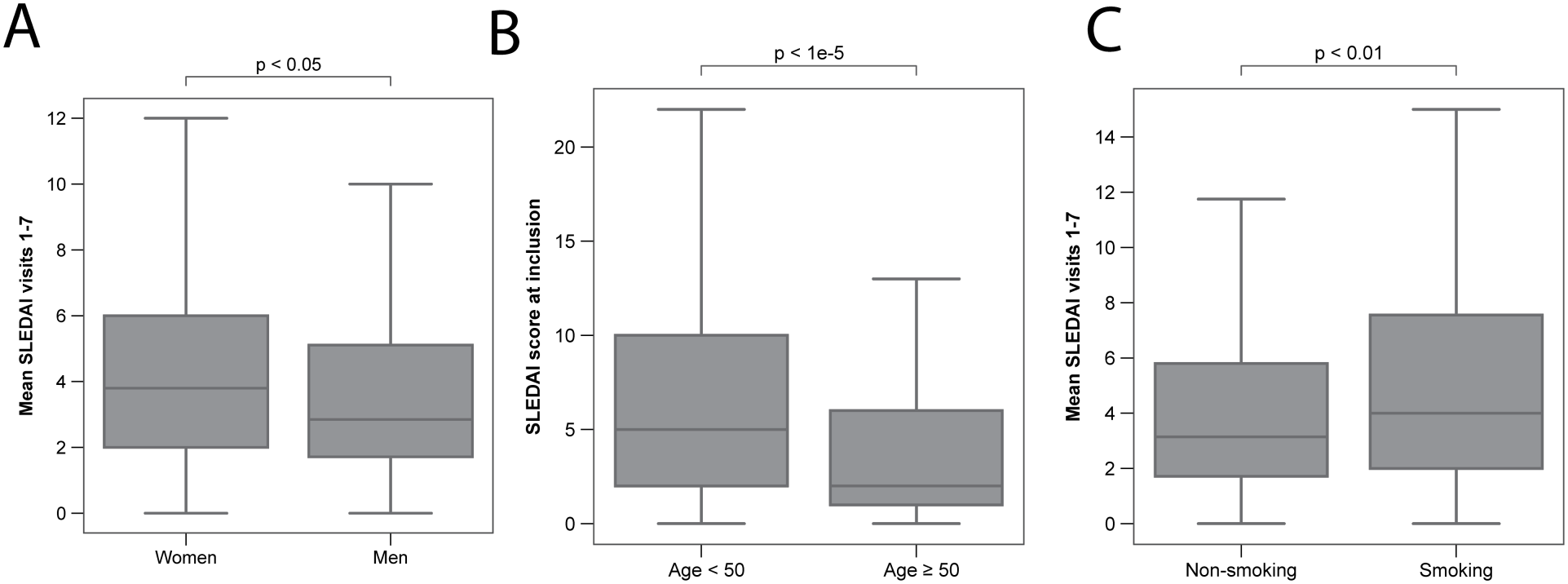
Disease activity by sex, age at inclusion, and smoking status. Mean SLEDAI over visits 1–7 in (**A**) women and men, (**B**) patients younger than 50 years and patients aged 50 years or older at inclusion, and (**C**) smokers and non-smokers at visit. Boxes show the median and interquartile range (IQR), whiskers the ±1.5 × IQR range. p-values are from two-sided Mann–Whitney U tests, Holm-corrected.SLEDAI, Systemic Lupus Erythematosus Disease Activity Index

**Figure S3.**
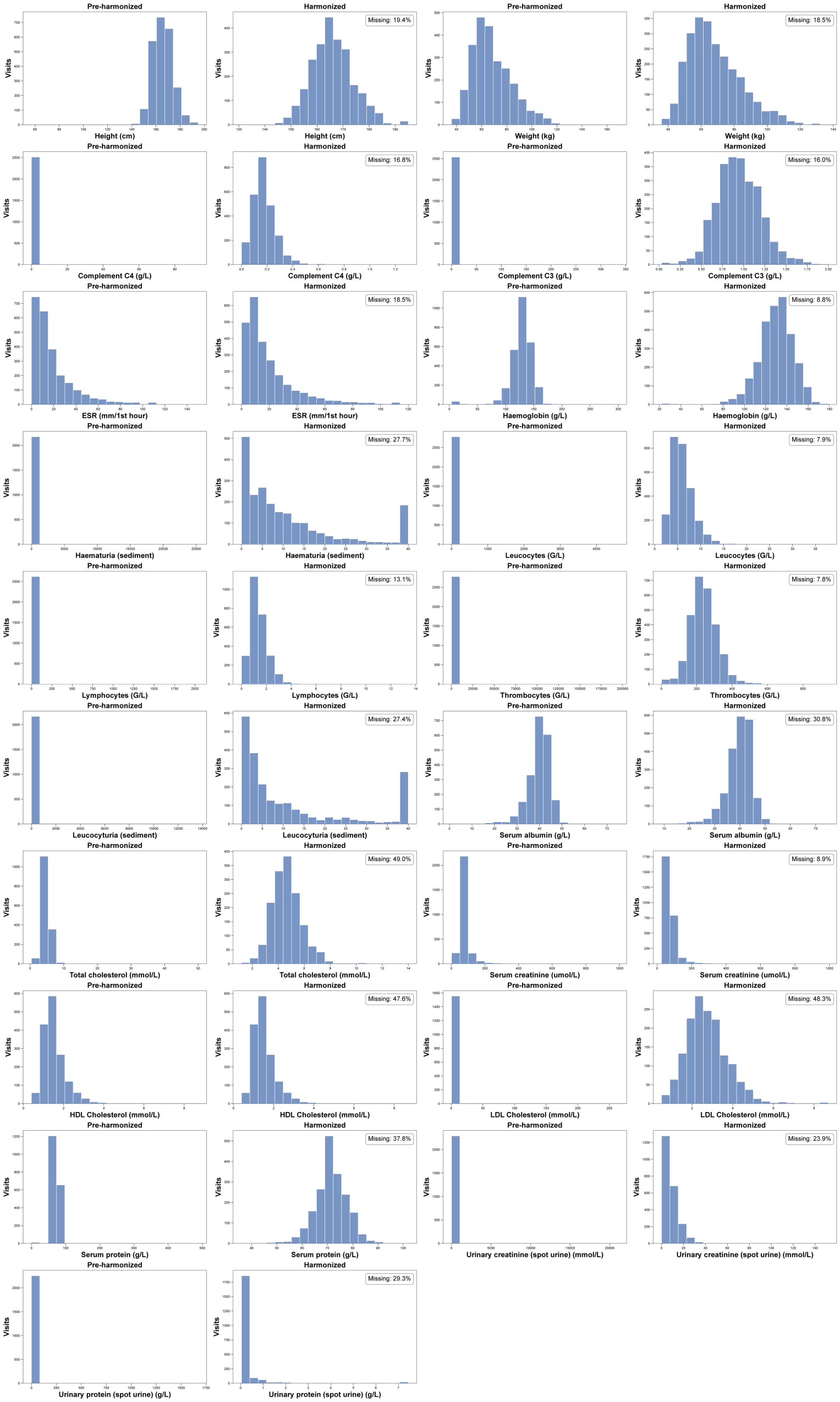
Distributions of continuous variables before and after harmonization. For each continuous variable, histograms show the recorded values before (left) and after (right) harmonization with missingness in the top right box; the y axis gives the number of visits. The harmonization rules and the numbers of changed and removed values are listed in Table S1.

**Figure S4.**
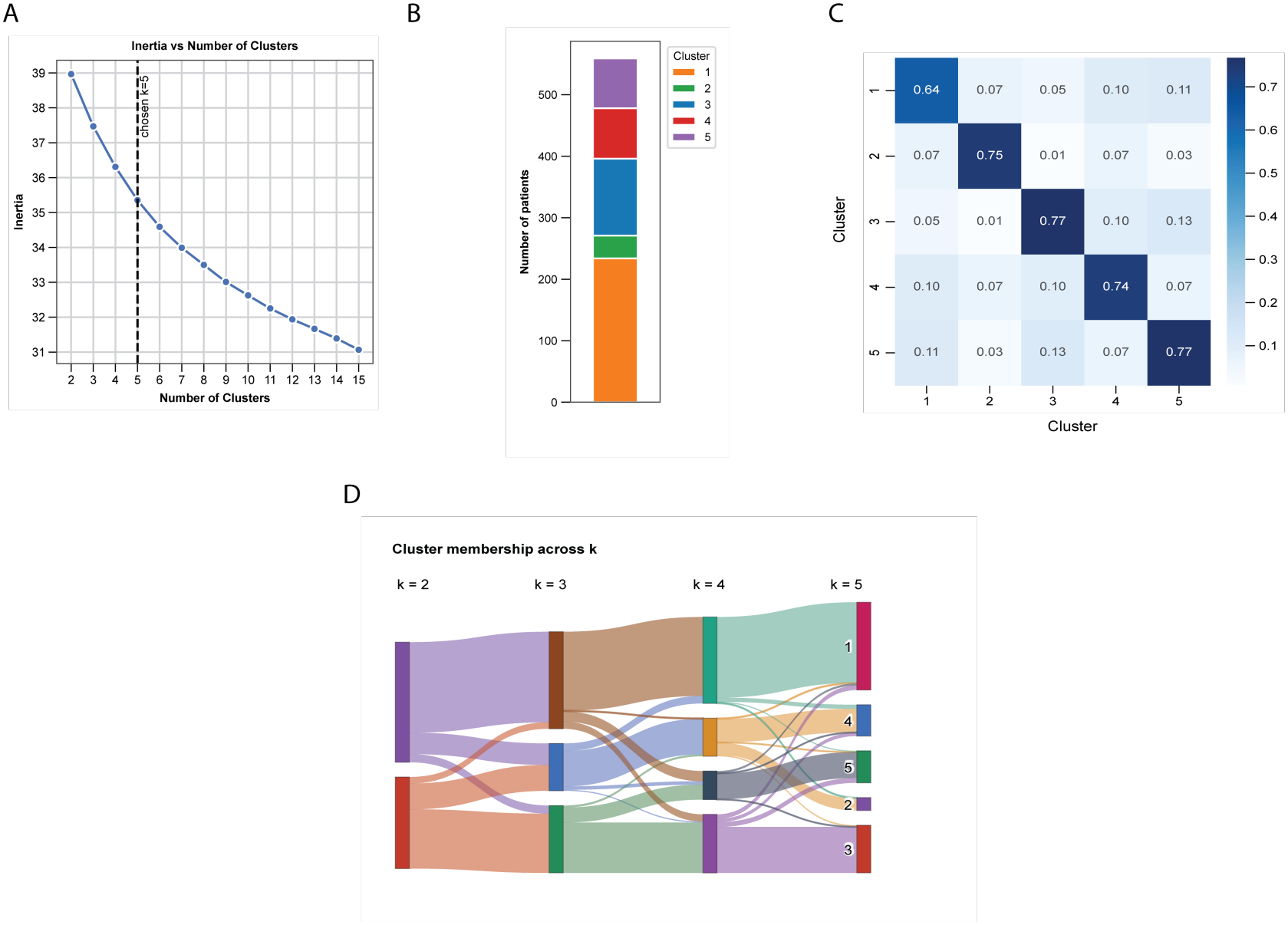
Number of clusters and cohesion of the consensus clusters. (**A**) Mean inertia of the clusterings of the five models for 2–15 clusters; the dashed line marks the chosen number. (**B**) Cluster assignement distribution on the training set (n = 559) (**C**) Mean co-association between patients of the same consensus cluster (diagonal) and of different clusters (off diagonal). (**D**) Assignment of the patients (n = 559) in the consensus solutions with two to five clusters; band width is proportional to the number of patients, and the clusters of the five-cluster solution are numbered as in Figure 3.

**Figure S5.**
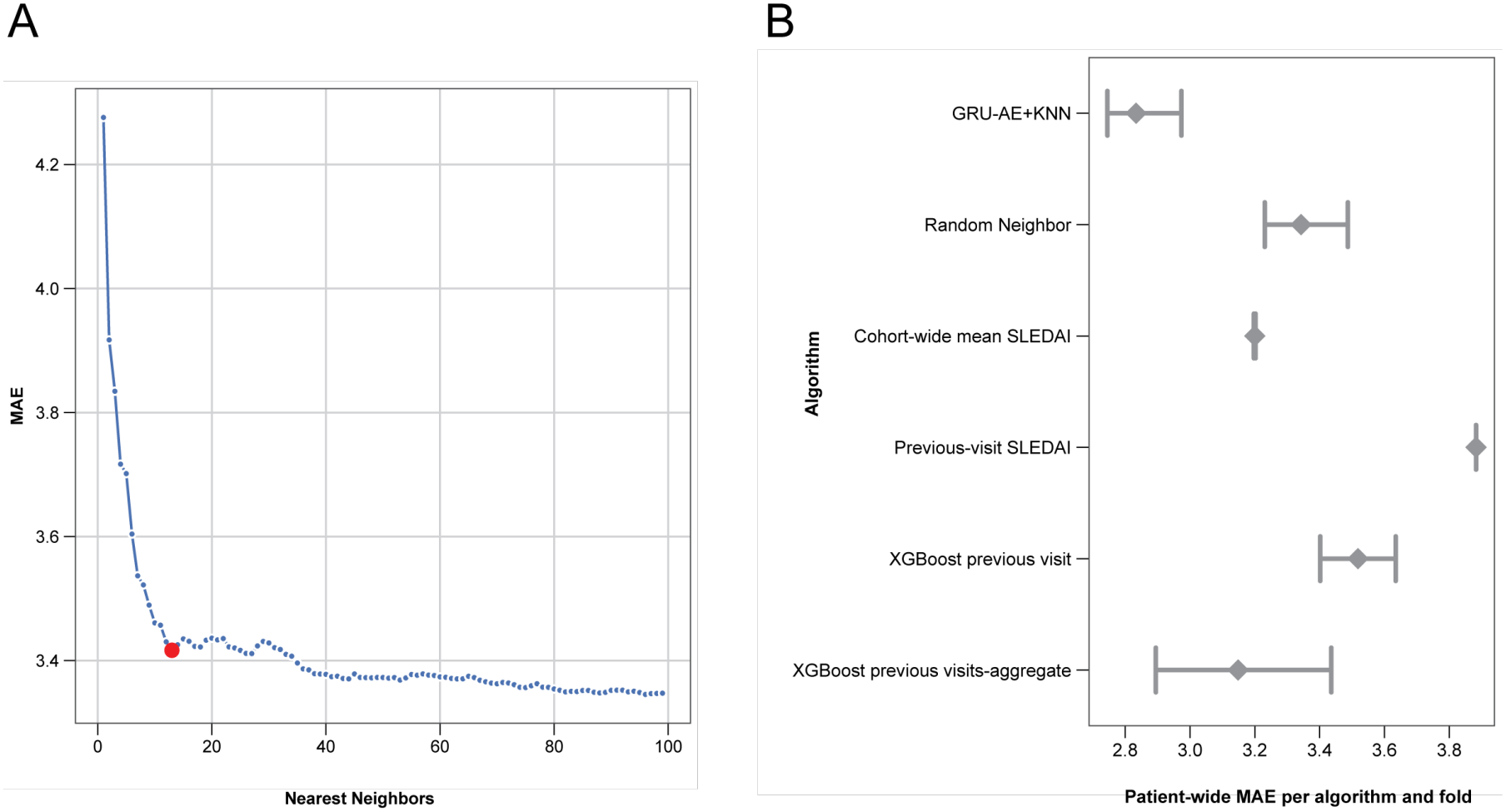
Prediction of the SLEDAI at the next visit from the visit embeddings. (**A**) Mean absolute error (MAE) of the nearest-neighbor prediction in the validation patients by number of neighbors; the red point marks the number k chosen. (**B**) MAE in the held-out patients (n = 63 patients) for the nearest-neighbor prediction from the gated recurrent unit autoencoder (GRU-AE) embeddings and for five comparators: randomly chosen neighbors, the cohort mean, the previous SLEDAI carried forward, and XGBoost trained on the previous visit or on all previous visits. Points show the mean and bars the standard deviation over the five models. SLEDAI, Systemic Lupus Erythematosus Disease Activity Index.

**Figure S6.**
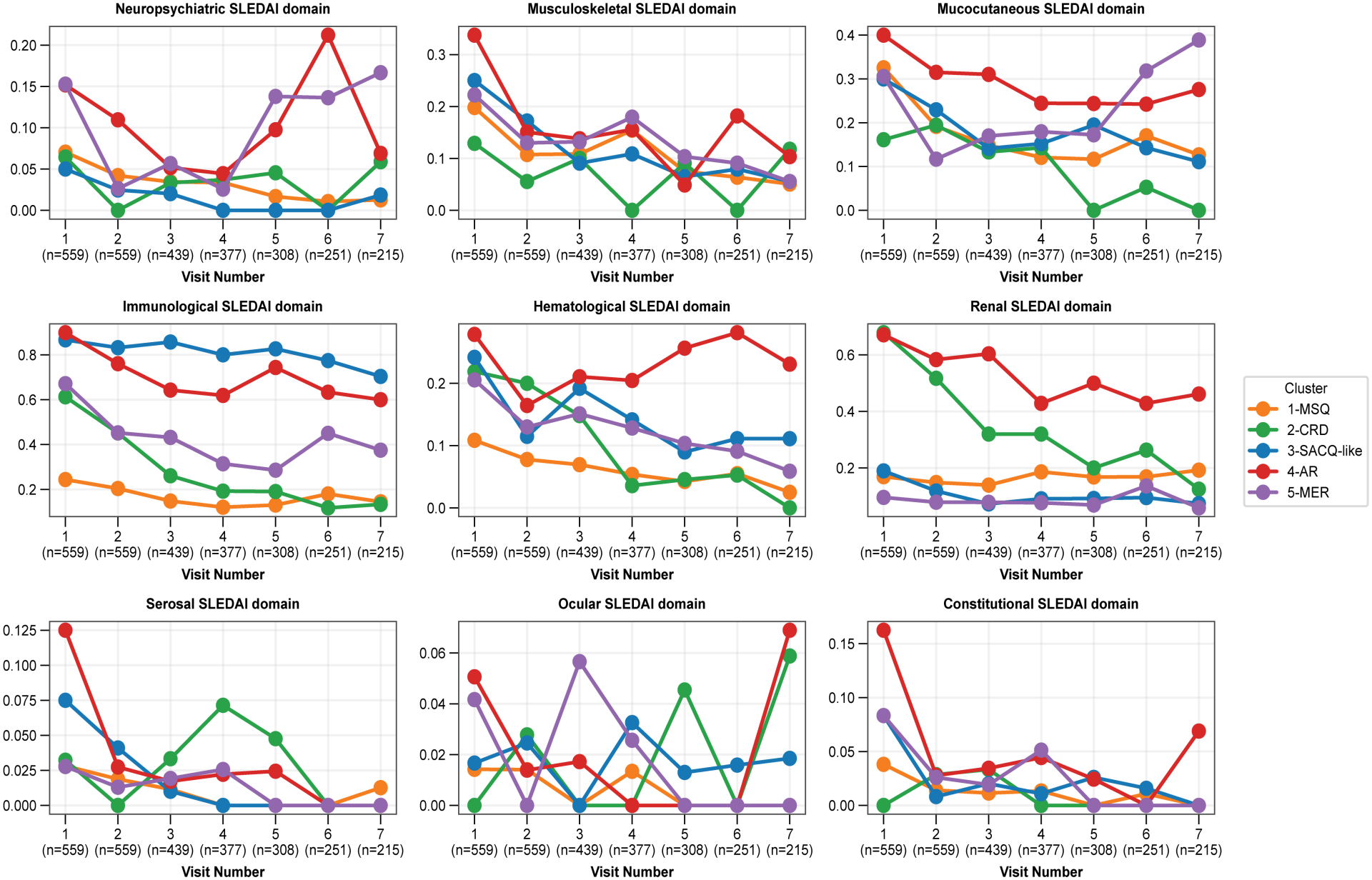
Involvement of the SLEDAI organ domains per visit in the five trajectory clusters. Percentage of the training patients (n = 559) of each cluster with at least one item of the given domain present at the indicated visits. SLEDAI, Systemic Lupus Erythematosus Disease Activity Index. Clusters: MSQ, mild, serologically quiescent; CRD, chronic renal damage; SACQ-like, serologically active clinically quiescent-like; AR, active renal; MER, serologically moderate extrarenal.

**Figure S7.**
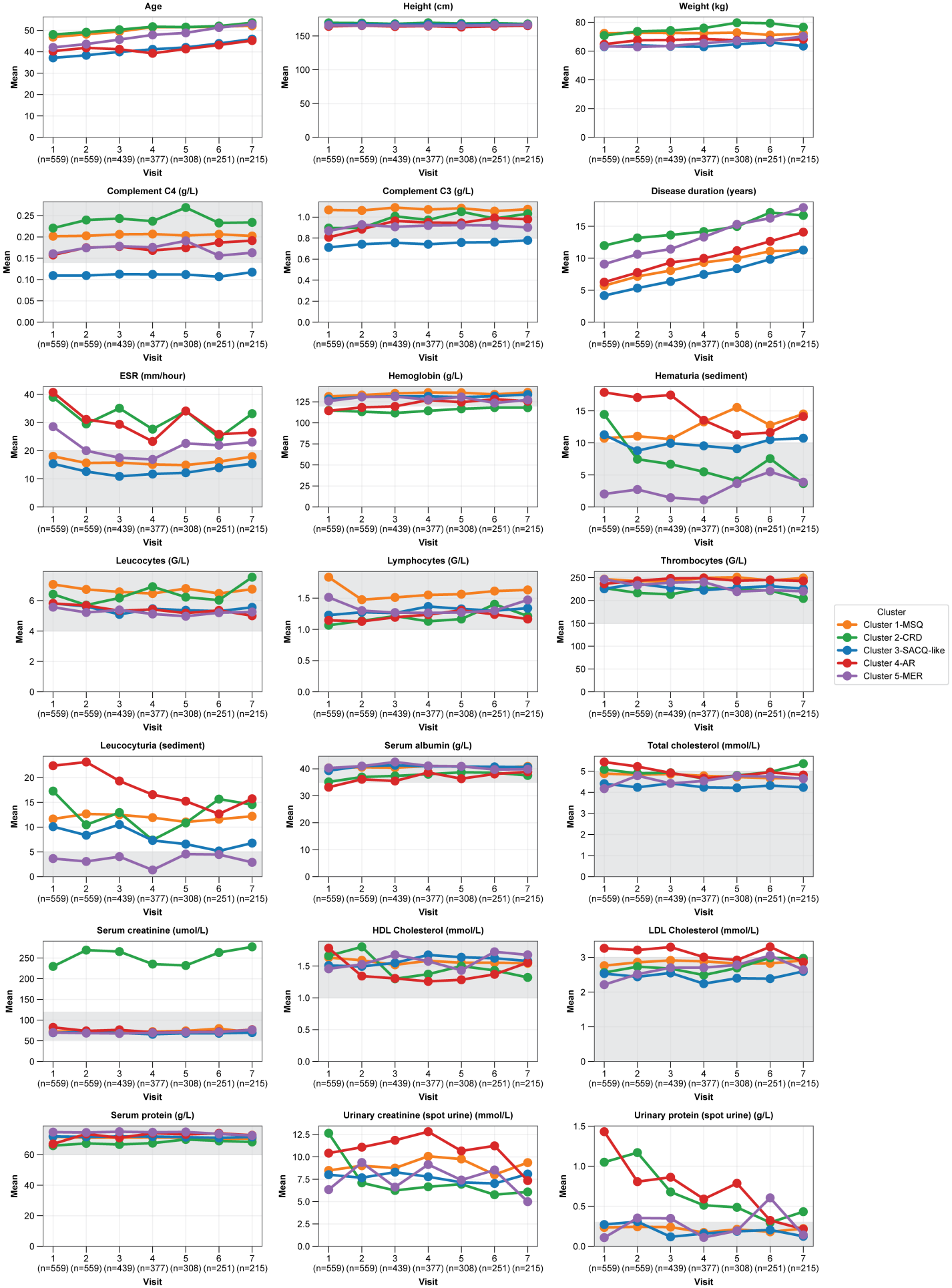
Clinical and laboratory variables per visit in the five trajectory clusters. Mean of each variable per visit in the training patients of each cluster. Gray bands mark the reference range.

**Figure S8.**
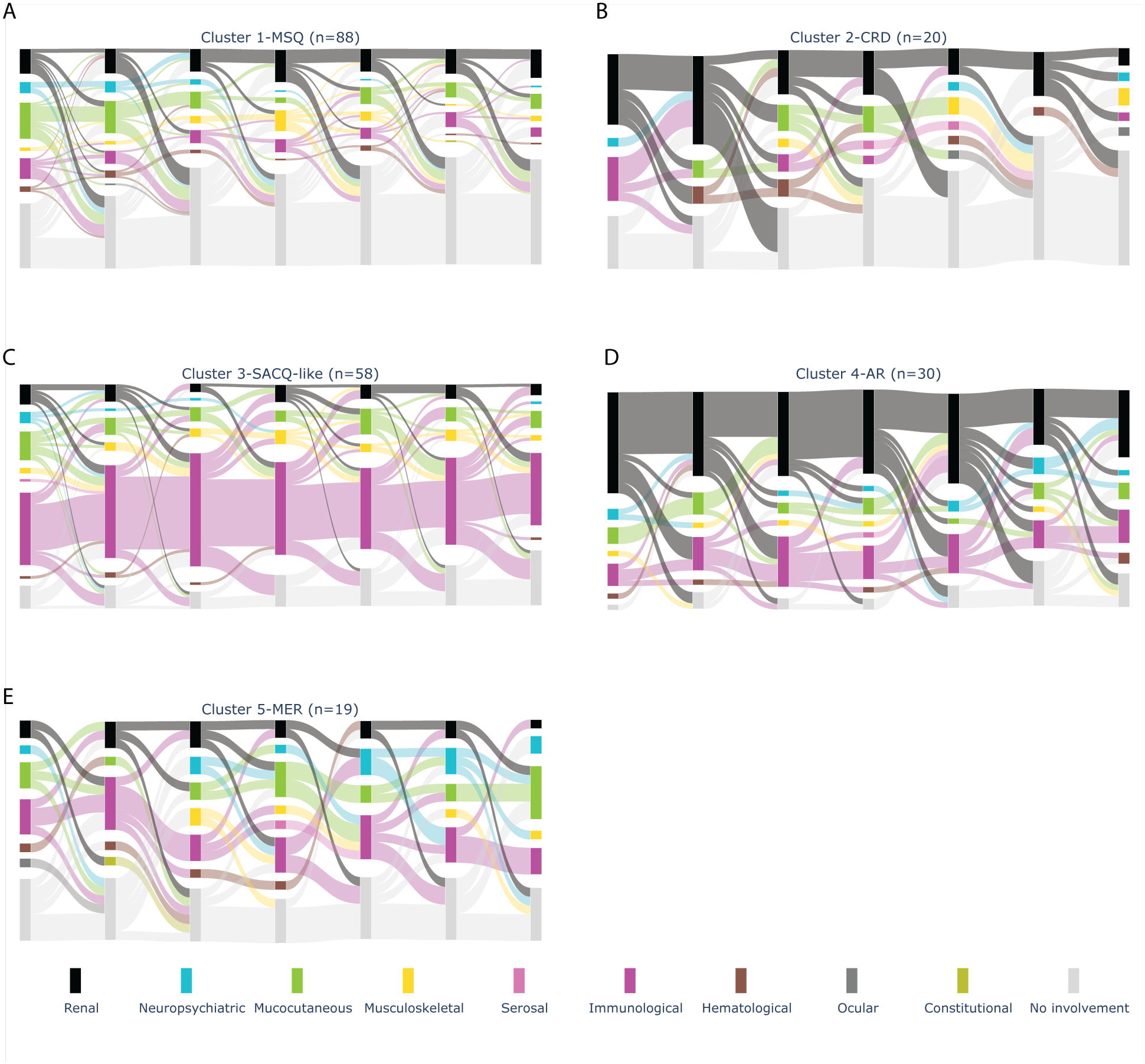
Transitions between dominant states in patients with all seven visits. (**A–E**) State of each patient at visits 1–7 in MSQ (A; n = 88), CRD (B; n = 20), SACQ-like (C; n = 58), AR (D; n = 30), and MER (E; n = 19). Each visit was assigned to the most severe SLEDAI organ domain involved. Band width is proportional to the number of patients. SLEDAI, Systemic Lupus Erythematosus Disease Activity Index

**Figure S9.**
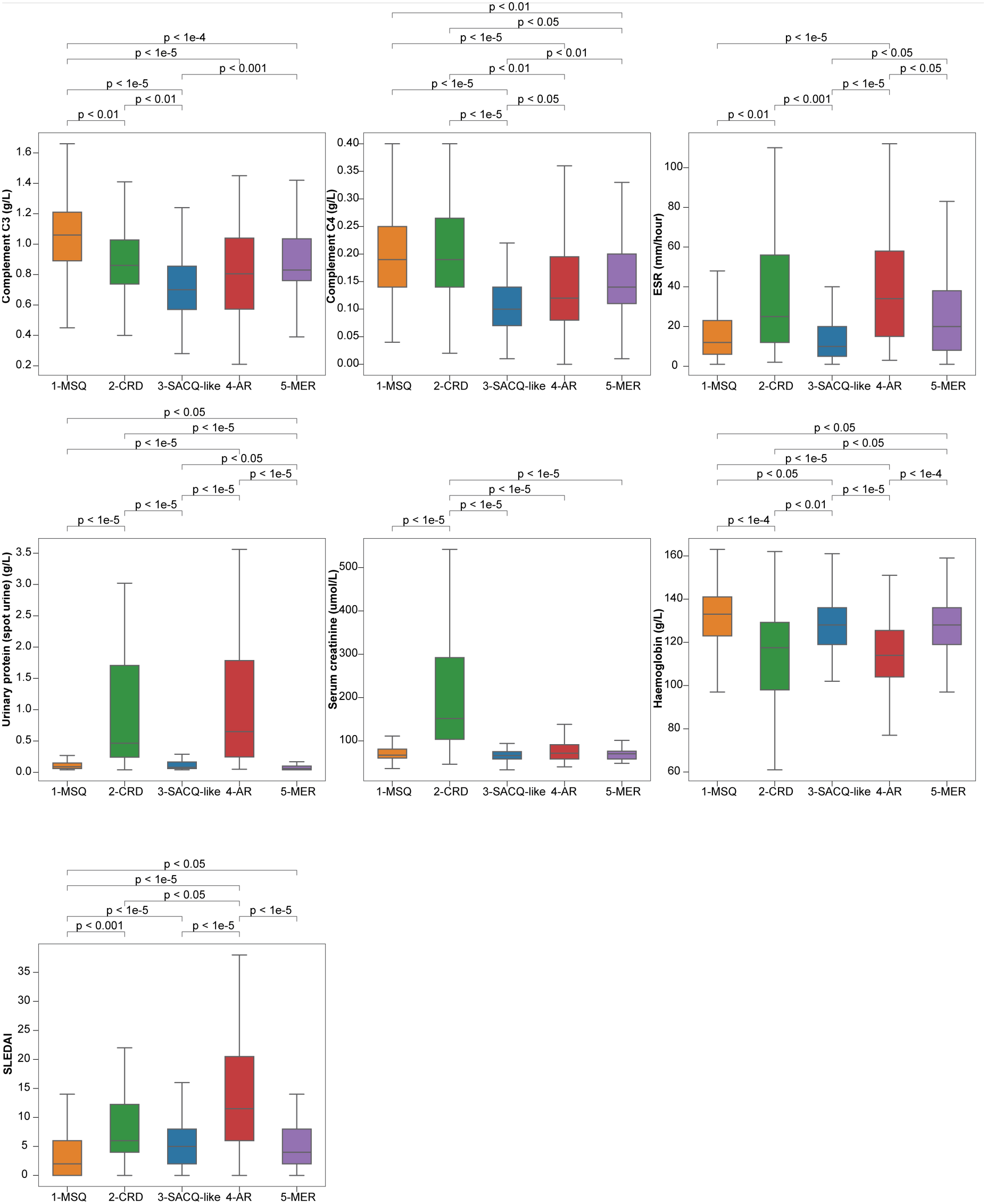
Laboratory values and SLEDAI at the first visit in the five trajectory clusters. C3, C4, ESR, urinary protein, serum creatinine, hemoglobin, and SLEDAI at the first visit in the training patients of each cluster. Boxes show the median and interquartile range (IQR), whiskers the ±1.5 × IQR range. p-values are from Mann–Whitney U tests with Holm correction; only p-values below 0.05 are shown. As features compared were used in clustering, p-values are purely descriptive. ESR, erythrocyte sedimentation rate; SLEDAI, Systemic Lupus Erythematosus Disease Activity Index.

**Figure S10.**
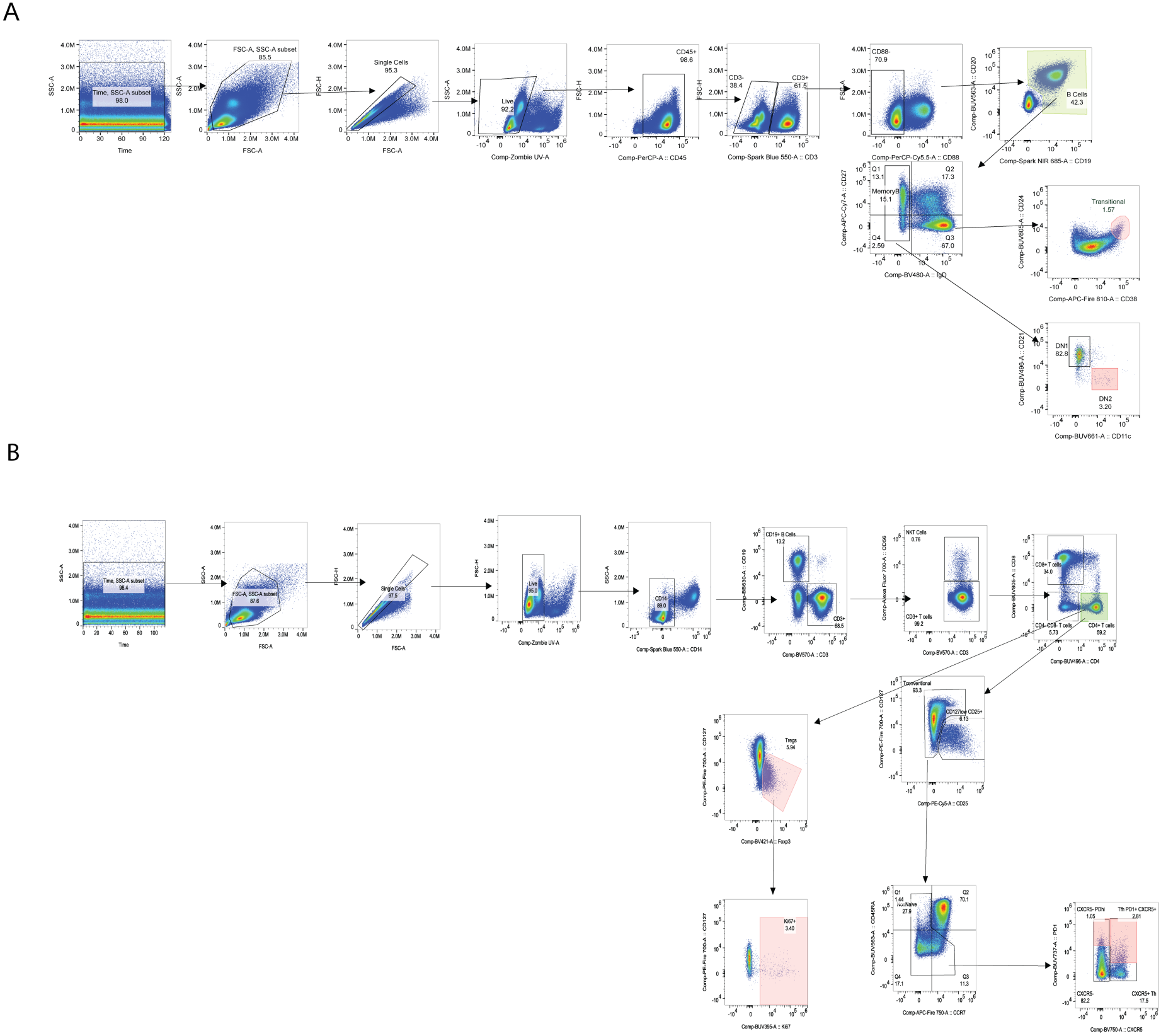
Gating strategy for B cells and CD4+ T cells. (**A**) B cell panel. (**B**) T cell panel. Plots show one representative patient. Gates shaded green give the cells used for the unsupervised analysis (B cells and CD4^+^ T cells). Gates shaded red give the populations quantified by manual gating: transitional and DN2 B cells in (A); Treg cells (CD127^low^FOXP3^hi^), Ki-67^+^ Treg cells, Tfr cells (CXCR5^+^ cells among CD127^low^CD25^+^ CD4^+^ T cells), CXCR5^-^PD-1^hi^ Th cells, and cTfh cells (CXCR5^+^PD-1^+^) in (B). CXCR5^-^PD-1^hi^ Th cells and cTfh cells were gated among non-naïve conventional CD4^+^ T cells. Numbers are percentages of the parent population. cTfh, circulating T follicular helper; DN2, double-negative 2; Th, T helper; Treg, regulatory T.

**Figure S11.**
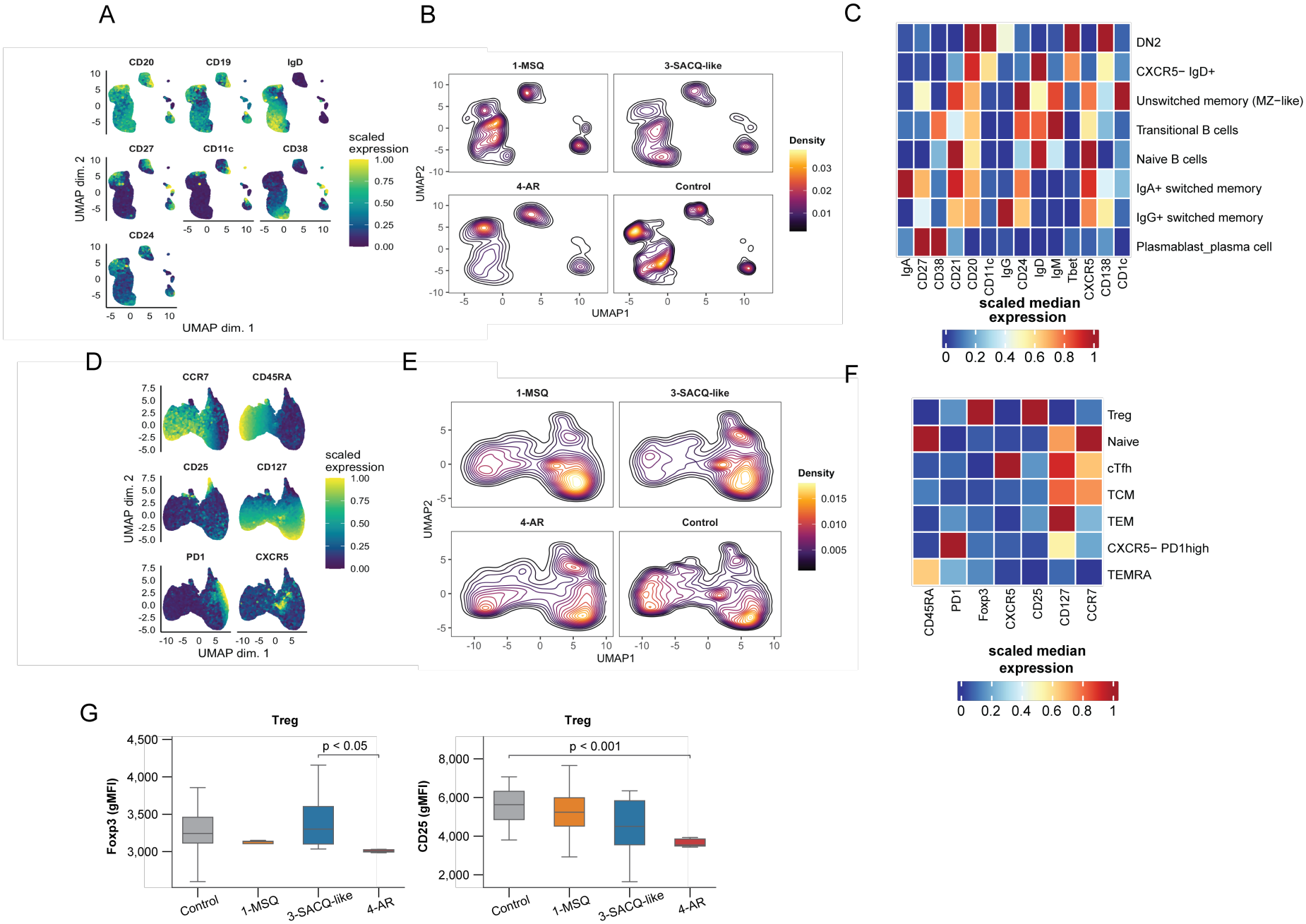
Marker expression and UMAP distribution of B cells and CD4+ T cells, FOXP3 and CD25 expression of Treg cells. (**A**) Scaled expression of CD20, CD19, IgD, CD27, CD11c, CD38, and CD24 on the B cells of Figure 7A. (**B**) Density of the B cells of controls and of each cluster on the same UMAP. (**C**) Scaled median expression of 14 markers (columns) in the eight B cell populations (rows) of Figure 7A. (**D**) Scaled expression of CCR7, CD45RA, CD25, CD127, PD-1, and CXCR5 on the CD4^+^ T cells of Figure 7D. (**E**) Density of the CD4^+^ T cells of controls and of each cluster on the same UMAP. (**F**) Scaled median expression of seven markers (columns) in the seven CD4^+^ T cell populations (rows) of Figure 7D. (**G**) Expression of FOXP3 and CD25, as geometric mean fluorescence intensity (gMFI), in manually gated Treg cells (CD127^low^FOXP3^hi^). In (C) and (F), the median expression was scaled separately for each marker, from 0 (blue) in the population with the lowest median to 1 (red) in the population with the highest. In (G), group sizes, boxes, whiskers, and p-values as in Figure 7. cTfh, circulating T follicular helper; DN2, double-negative 2; MZ, marginal zone; TCM, central memory T; TEM, effector memory T; TEMRA, effector memory T re-expressing CD45RA; Treg, regulatory T; UMAP, uniform manifold approximation and projection.

## Supplementary tables

**Table S1:** Variables used by the model and variables used to compare the trajectory clusters.

| **Category** | **Parameter name** | **Per-timepoint or static** | **Value** | **Continuous value preprocessing** | **N changed** | **N removed** | **Usage** |
|---|---|---|---|---|---|---|---|
| **SLEDAI-associated symptoms** | Organic brain syndrome (obd) | Per-timepoint | Binary |  |  |  | Reconstruction |
|  | Psychosis (psy) | Per-timepoint | Binary |  |  |  | Reconstruction |
|  | Recent onset seizure (sei) | Per-timepoint | Binary |  |  |  | Reconstruction |
|  | Cranial nerve disorder (crn) | Per-timepoint | Binary |  |  |  | Reconstruction |
|  | Lupus Headache (hea) | Per-timepoint | Binary |  |  |  | Reconstruction |
|  | New onset stroke (str) | Per-timepoint | Binary |  |  |  | Reconstruction |
|  | Arthritis (ari) | Per-timepoint | Binary |  |  |  | Reconstruction |
|  | Myositis (myo) | Per-timepoint | Binary |  |  |  | Reconstruction |
|  | Inflamatory rash (mal) | Per-timepoint | Binary |  |  |  | Reconstruction |
|  | Mucosal ulcers (aph) | Per-timepoint | Binary |  |  |  | Reconstruction |
|  | Alopecia (alo) | Per-timepoint | Binary |  |  |  | Reconstruction |
|  | Vasculitis (eva) | Per-timepoint | Binary |  |  |  | Reconstruction |
|  | Low complement (tco) | Per-timepoint | Binary |  |  |  | Reconstruction |
|  | High DNA binding (dna) | Per-timepoint | Binary |  |  |  | Reconstruction |
|  | WBC < 3 G/L (leu) | Per-timepoint | Binary |  |  |  | Reconstruction |
|  | Platelets < 100 G/L (pla) | Per-timepoint | Binary |  |  |  | Reconstruction |
|  | Proteinuria (pro) | Per-timepoint | Binary |  |  |  | Reconstruction |
|  | RBC urinary casts (urc) | Per-timepoint | Binary |  |  |  | Reconstruction |
|  | Hematuria (hum) | Per-timepoint | Binary |  |  |  | Reconstruction |
|  | Pyuria (pyu) | Per-timepoint | Binary |  |  |  | Reconstruction |
|  | Pericarditis (per) | Per-timepoint | Binary |  |  |  | Reconstruction |
|  | Pleuritis (ple) | Per-timepoint | Binary |  |  |  | Reconstruction |
|  | Visual disturbance (vis) | Per-timepoint | Binary |  |  |  | Reconstruction |
|  | Temp >100.4 °F (38°C) (fev) | Per-timepoint | Binary |  |  |  | Reconstruction |
| **Patient-specific** | Height | Per-timepoint | Continuous (cm) | When height was less than 130 there was human error mixing weight and height and we swapped them | 4 | 2 | Encoder-only |
|  | Weight | Per-timepoint | Continuous (kg) | When height was less than 130 there was human error mixing weight and height and we swapped them | 4 | 0 | Encoder-only |
|  | Age | Per-timepoint | Continuous (years) |  |  |  | Encoder-only |
|  | Sex | Static | Binary |  |  |  | Encoder-only |
|  | Time since-diagnosis | Per-timepoint | Continuous (years) |  |  |  | Encoder-only |
|  | Months since last visit | Per-timepoint | Continuous (months) |  |  |  | Encoder-only |
|  | Pregnancy since-follow-up | Per-timepoint | Binary |  |  |  | Encoder-only |
|  | Hospital admission | Per-timepoint | Binary |  |  |  | Encoder-only |
|  | Smoking | Per-timepoint | Binary |  |  |  | Encoder-only |
| **Inclusion** | Malar rash | Static | Binary |  |  |  | Encoder-only |
|  | Discoid rash | Static | Binary |  |  |  | Encoder-only |
|  | Photosensitivity | Static | Binary |  |  |  | Encoder-only |
|  | Oral or Nasal ulcers | Static | Binary |  |  |  | Encoder-only |
|  | Arthritis | Static | Binary |  |  |  | Encoder-only |
|  | Pleuritis | Static | Binary |  |  |  | Encoder-only |
|  | Pericarditis | Static | Binary |  |  |  | Encoder-only |
|  | Renal disorder | Static | Binary |  |  |  | Encoder-only |
|  | Seizures | Static | Binary |  |  |  | Encoder-only |
|  | Psychosis | Static | Binary |  |  |  | Encoder-only |
|  | Other disease manifestation | Static | Binary |  |  |  | Encoder-only |
|  | Ever anti-dsDNA antibodies | Static | Binary |  |  |  | Encoder-only |
|  | Ever Anti-SSA/SSB antibodies | Static | Binary |  |  |  | Encoder-only |
|  | Ever antiphospholipid antibodies | Static | Binary |  |  |  | Encoder-only |
|  | Ever Anti-Smith antibodies | Static | Binary |  |  |  | Encoder-only |
|  | Ever anti-RNP antibodies | Static | Binary |  |  |  | Encoder-only |
|  | Comorbidity brain cancer | Static | Binary |  |  |  | Encoder-only |
|  | Comorbidity breast cancer | Static | Binary |  |  |  | Encoder-only |
|  | Comorbidity cervix cancer | Static | Binary |  |  |  | Encoder-only |
|  | Comorbidity colon cancer | Static | Binary |  |  |  | Encoder-only |
|  | Comorbidity kidney cancer | Static | Binary |  |  |  | Encoder-only |
|  | Comorbidity leukemia | Static | Binary |  |  |  | Encoder-only |
|  | Comorbidity liver cancer | Static | Binary |  |  |  | Encoder-only |
|  | Comorbidity lung cancer | Static | Binary |  |  |  | Encoder-only |
|  | Comorbidity lymphoma | Static | Binary |  |  |  | Encoder-only |
|  | Comorbidity melanoma | Static | Binary |  |  |  | Encoder-only |
|  | Comorbidity prostate cancer | Static | Binary |  |  |  | Encoder-only |
|  | Comorbidity basal skin cancer | Static | Binary |  |  |  | Encoder-only |
|  | Comorbidity squamous skin cancer | Static | Binary |  |  |  | Encoder-only |
|  | Comorbidity urothelial cancer | Static | Binary |  |  |  | Encoder-only |
|  | Cerebral vascular disease | Static | Binary |  |  |  | Encoder-only |
|  | Comorbidity chronic heart failure | Static | Binary |  |  |  | Encoder-only |
|  | Chronic kidney disease: no dialysis | Static | Binary |  |  |  | Encoder-only |
|  | Chronic kidney disease: with dialysis | Static | Binary |  |  |  | Encoder-only |
|  | Coeliac disease | Static | Binary |  |  |  | Encoder-only |
|  | Conary heart disease | Static | Binary |  |  |  | Encoder-only |
|  | Treated diabeted | Static | Binary |  |  |  | Encoder-only |
|  | Graves disease | Static | Binary |  |  |  | Encoder-only |
|  | Hashimoto thyroiditis | Static | Binary |  |  |  | Encoder-only |
|  | Thyroiditis (unspecified) | Static | Binary |  |  |  | Encoder-only |
|  | Has autoimmune | Static | Binary |  |  |  | Encoder-only |
|  | Has malignancy | Static | Binary |  |  |  | Encoder-only |
|  | Has cardivascular or respiratory comorbidity | Static | Binary |  |  |  | Encoder-only |
|  | has Metabolic-endocrine-renal comorbidity | Static | Binary |  |  |  | Encoder-only |
|  | Has chronic infection | Static | Binary |  |  |  | Encoder-only |
|  | HBV | Static | Binary |  |  |  | Encoder-only |
|  | HCV | Static | Binary |  |  |  | Encoder-only |
|  | HIV | Static | Binary |  |  |  | Encoder-only |
|  | Treated Hyperlipidemia | Static | Binary |  |  |  | Encoder-only |
|  | Treated hypertension | Static | Binary |  |  |  | Encoder-only |
|  | Peripheral vascular disease | Static | Binary |  |  |  | Encoder-only |
|  | Pulmonary embolism | Static | Binary |  |  |  | Encoder-only |
|  | Pernicious anemia (Biermer) | Static | Binary |  |  |  | Encoder-only |
|  | Reumatoid arthritis | Static | Binary |  |  |  | Encoder-only |
|  | Secondary Sjorgens | Static | Binary |  |  |  | Encoder-only |
|  | M. tuberculosis | Static | Binary |  |  |  | Encoder-only |
|  | Renal transplant | Static | Binary |  |  |  | Encoder-only |
|  | Other comorbidity | Static | Binary |  |  |  | Encoder-only |
| **Lab values (Hematology)** | History of pregnancy morbidity | Static | Binary |  |  |  | Encoder-only |
|  | Erythrocyte sedimentation rate | Per-timepoint | mm/1<sup>st</sup> hour | 0-120 as per guidelines | 0 | 1 | Reconstruction |
|  | Lymphocytes | Per-timepoint | G/l (inferred) | Transform based on leucocyte ratio for M/L cases | 6 | 101 | Reconstruction |
|  | Leucocytes | Per-timepoint | G/l | 1-50 as per guidelines | 0 | 6 | Reconstruction |
|  | LDL | Per-timepoint | mmol/L | Transformed mg/dl to mmol/l | 4 | 0 | Reconstruction |
|  | HDL | Per-timepoint | mmol/L | None | 0 | 0 | Reconstruction |
|  | Cholesterol | Per-timepoint | mmol/L | 1.00-20.00 as per guidelines | 0 | 4 | Reconstruction |
|  | Hemoglobulin | Per-timepoint | g/L | 20-200 as per guidelines | 0 | 33 | Reconstruction |
|  | Serum protein | Per-timepoint | g/L (inferred) | g/dl transformed to g/L. <1 and >400 was removed due to unknown units | 7 | 6 | Reconstruction |
|  | Serum albumin | Per-timepoint | g/L (inferred) | g/dl values transformed to g/L | 0 | 3 | Reconstruction |
|  | Serum creatinine | Per-timepoint | umol/L | 20-1000 as per guidelines | 0 | 4 | Reconstruction |
|  | Complement 4 | Per-timepoint | g/L | 0.0-1.5 as per guidelines | 0 | 8 | Reconstruction |
|  | Complement 3 | Per-timepoint | g/L | 0.0-2.0 as per guidelines | 0 | 10 | Reconstruction |
| **Lab values (Urine)** | Thrombocytes | Per-timepoint | G/L (inferred) | Transformed M/L to G/L | 1 | 0 | Reconstruction |
|  | Hematuria (sediment) | Per-timepoint |  | Mixing of HPF to cells/ul. We capped at 40 as HPF cannot be more than 40. | 0 | 166 | Reconstruction |
|  | Leukocyturia (sediment) | Per-timepoint |  | Mixing of HPF to cells/ul. We capped at 40 as HPF cannot be more than 40. | 0 | 262 | Reconstruction |
|  | Urine protein (spot urine) | Per-timepoint | g/L (inferred) | >100 was removed as outliers<br>Values of 0 were removed as they could not be detected for some hospitals. Values of <0.04 where clipped to 0.04<br>Capping at top 99%. | 213 | 127 | Reconstruction |
|  | Urine creatinine (spot urine) | Per-timepoint | mmol/L (inferred) | Values more than 500 are suspected for μmol/l thus we divided by 1000. 0 values was removed | 11 | 7 | Reconstruction |
|  | Glomerular type erythrocytes | Per-timepoint | Binary |  |  |  | Reconstruction |
|  | Proteinuria (stix) | Per-timepoint | Categorical |  |  |  | Reconstruction |
|  | Hematuria (stix) | Per-timepoint | Categorical |  |  |  | Reconstruction |
|  | Leukocyturia (stix) | Per-timepoint | Categorical |  |  |  | Reconstruction |
| **External data** | Histologically proven Lupus-Nephritis class | Different timepoints | Categorical |  |  |  | Validation |
|  | Ancestry | Static | Categorical |  |  |  | Validation |
|  | Corticosteroids dose | Per-timepoint | Continuous |  |  |  | Validation |
|  | PGA | Per-timepoint | Categorical |  |  |  | Validation |
|  | SLICC-SDI score | Per-timepoint | Ordinal |  |  |  | Validation |
|  | Treatment | Per-timepoint | Binary |  |  |  | Validation |

**Table S2.** Distribution of the training and held-out patients across the five trajectory clusters.

| **Cluster** | **Training (%)** | **Held-out (%)** |
|---|---|---|
| **1** | 42 | 38 |
| **2** | 7 | 2 |
| **3** | 22 | 24 |
| **4** | 15 | 16 |
| **5** | 14 | 21 |

**Table S3.** Reconstruction of withheld values in the held-out patients.

| **Method** | **Binary (F1)** | **Continuous (MAE)** |
|---|---|---|
| **GRU-AE** | **0.92 ± 0.002** | **0.56 ± 0.005** |
| **Cohort-mean** | 0.91 ± 0 | 0.66 ± 0.005 |

GRU-AE, gated recurrent unit autoencoder; MAE, mean absolute error.

**Table S4:** Features at the first visit that contributed most to the classification of each trajectory cluster.

|  | **1-MSQ** | **2-CRD** | **3-SACQ-like** | **4-AR** | **5-MER** |
|---|---|---|---|---|---|
| **Serum creatinine (umol/L)** | 0.011 (-) | 0.773 (+) | 0.054 (-) | 0.044 (-) | 0.018 (-) |
| **Haematuria (sediment)** | 0.095 (+) | 0 | 0.011 (+) | 0.022 (-) | 0.720 (-) |
| **Urinary protein (spot urine) (g/L)** | 0.042 (-) | 0.037 (+) | 0.051 (-) | 0.709 (+) | 0.113 (-) |
| **SLEDAI domain Anti-dsDNA antibodies** | 0.519 (-) | 0 | 0.005 (+) | 0.155 (+) | 0.012 (-) |
| **Complement C4 (g/L)** | 0.069 (+) | 0.056 (+) | 0.374 (-) | 0.031 (-) | 0.004 (-) |
| **SLEDAI domain Low complement** | 0.279 (-) | 0 | 0.337 (+) | 0.027 (-) | 0 |
| **Inclusion Renal disorder** | 0.022 (-) | 0.326 (+) | 0.002 (-) | 0 | 0 |
| **Complement C3 (g/L)** | 0.193 (+) | 0.009 (+) | 0.211 (-) | 0.026 (+) | 0.025 (+) |
| **Disease duration (years)** | 0.032 (-) | 0.027 (+) | 0.088 (-) | 0.056 (+) | 0.154 (+) |
| **Haemoglobin (g/L)** | 0.140 (+) | 0 | 0.072 (+) | 0.116 (-) | 0.018 (-) |
| **ESR (mm/1st hour)** | 0.094 (-) | 0.016 (+) | 0.135 (-) | 0.111 (+) | 0.041 (+) |
| **Leucocytes (G/L)** | 0.098 (+) | 0.116 (-) | 0.025 (-) | 0.061 (-) | 0.079 (-) |
| **Serum albumin (g/L)** | 0.007 (+) | 0.109 (-) | 0.076 (+) | 0.051 (-) | 0.029 (+) |
| **Comorbidity: Chronic kidney disease (CKD) on dialysis** | 0.097 (-) | 0.108 (+) | 0 | 0 | 0 |
| **age** | 0.068 (+) | 0.032 (+) | 0.108 (-) | 0.037 (-) | 0.015 (+) |
| **sledai** | 0.019 (-) | 0.033 (-) | 0.037 (-) | 0.101 (+) | 0.019 (+) |
| **Weight (kg)** | 0.052 (+) | 0 | 0.062 (-) | 0.043 (-) | 0.089 (-) |
| **Thrombocytes (G/L)** | 0.022 (+) | 0.028 (-) | 0.033 (-) | 0.014 (-) | 0.086 (+) |
| **Leucocyturia (sediment)** | 0.006 (+) | 0 | 0.057 (+) | 0.027 (+) | 0.076 (-) |
| **Height (cm)** | 0.009 (+) | 0.020 (+) | 0.011 (+) | 0.074 (-) | 0.015 (-) |
| **Urinary creatinine (spot urine) (mmol/L)** | 0.025 (-) | 0.005 (-) | 0.034 (+) | 0.024 (+) | 0.074 (-) |
| **SLEDAI domain Proteinuria** | 0 | 0 | 0 | 0.061 (+) | 0.010 (-) |
| **Hematuria(styx)_level_1.0** | 0.004 (-) | 0.003 (+) | 0.047 (+) | 0.059 (-) | 0 |
| **Inclusion has Metabolic-endocrine-renal comorbidity** | 0 | 0.053 (+) | 0 | 0.016 (-) | 0.009 (-) |
| **SLEDAI domain Vasculitis** | 0 | 0 | 0 | 0 | 0.051 (+) |
| **Inclusion Malar rash** | 0.013 (-) | 0 | 0 | 0.002 (+) | 0.042 (+) |
| **Pyuria(styx)_level_3.0** | 0 | 0.039 (+) | 0 | 0 | 0 |
| **Inclusion anti-Sm** | 0 | 0.035 (-) | 0.009 (-) | 0 | 0.027 (+) |

**Table S5:**
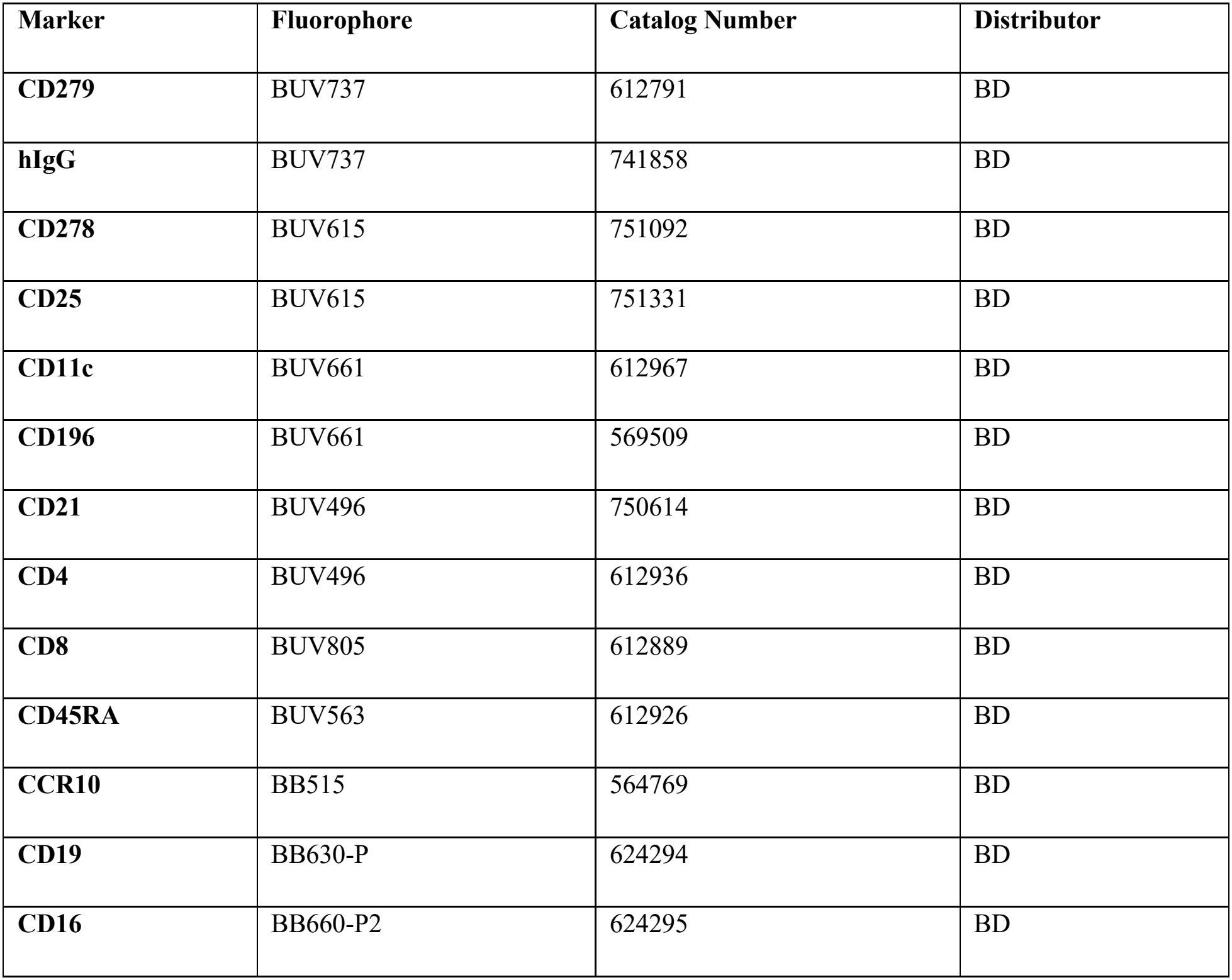
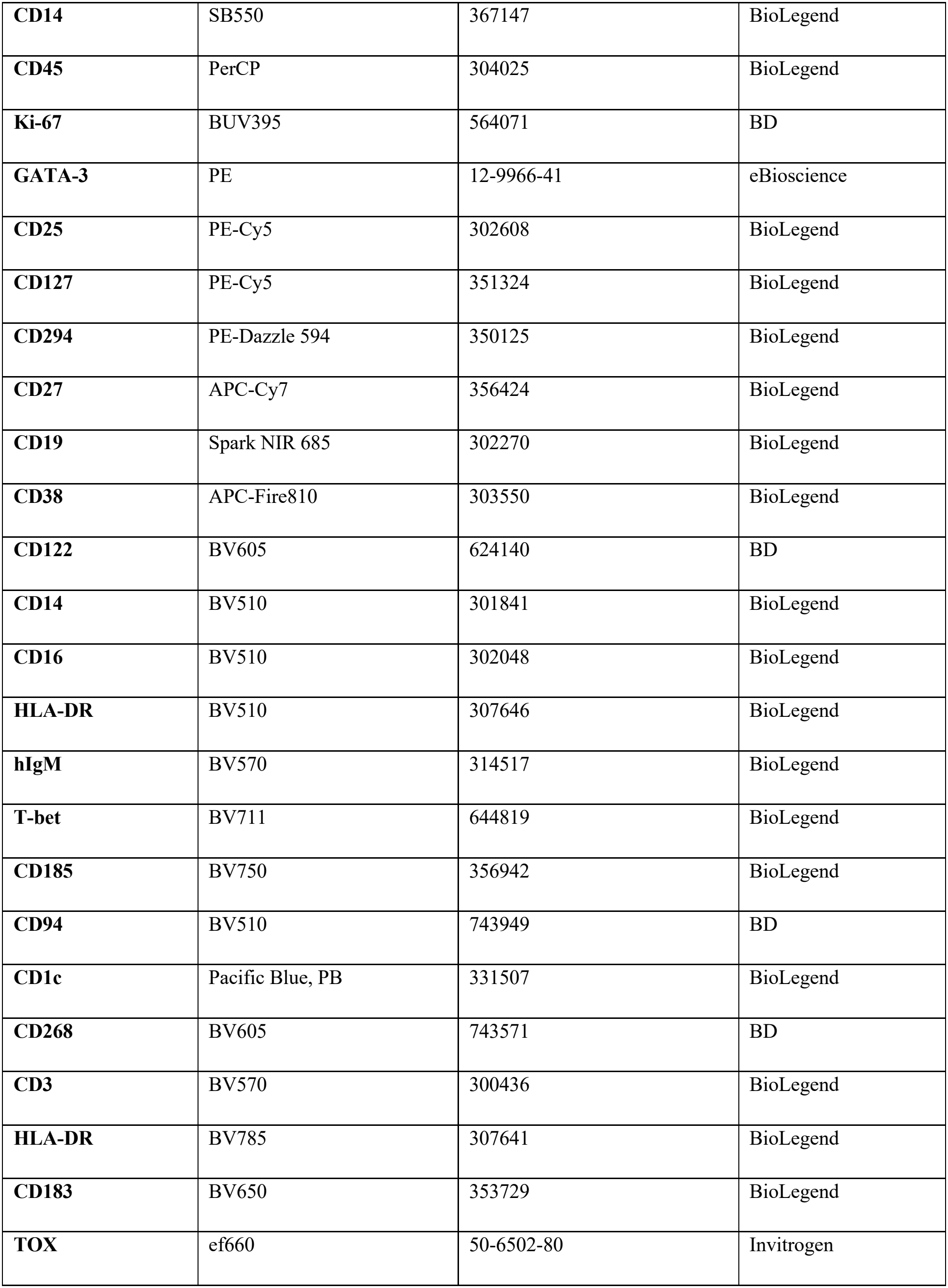
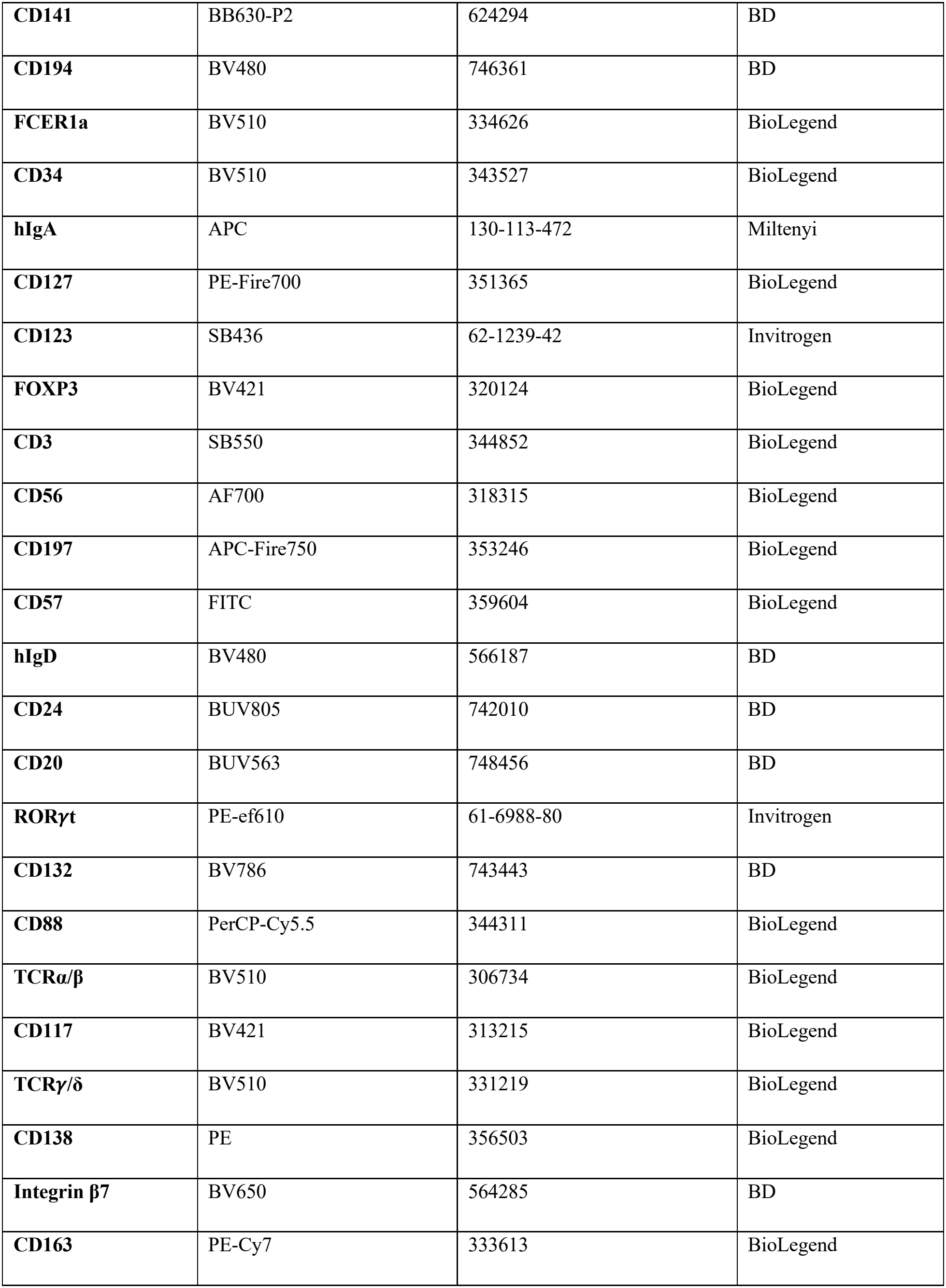
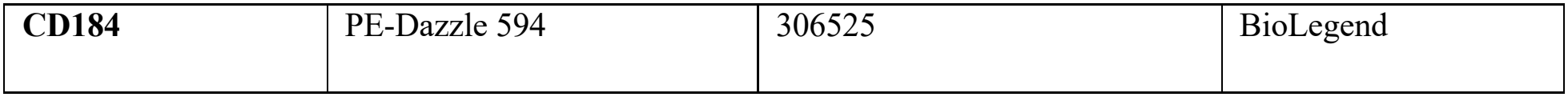
Antibodies used for flow cytometry.

| **Marker** | **Fluorophore** | **Catalog Number** | **Distributor** |
|---|---|---|---|
| **CD279** | BUV737 | 612791 | BD |
| **hIgG** | BUV737 | 741858 | BD |
| **CD278** | BUV615 | 751092 | BD |
| **CD25** | BUV615 | 751331 | BD |
| **CD11c** | BUV661 | 612967 | BD |
| **CD196** | BUV661 | 569509 | BD |
| **CD21** | BUV496 | 750614 | BD |
| **CD4** | BUV496 | 612936 | BD |
| **CD8** | BUV805 | 612889 | BD |
| **CD45RA** | BUV563 | 612926 | BD |
| **CCR10** | BB515 | 564769 | BD |
| **CD19** | BB630-P | 624294 | BD |
| **CD16** | BB660-P2 | 624295 | BD |
| **CD14** | SB550 | 367147 | BioLegend |
| **CD45** | PerCP | 304025 | BioLegend |
| **Ki-67** | BUV395 | 564071 | BD |
| **GATA-3** | PE | 12-9966-41 | eBioscience |
| **CD25** | PE-Cy5 | 302608 | BioLegend |
| **CD127** | PE-Cy5 | 351324 | BioLegend |
| **CD294** | PE-Dazzle 594 | 350125 | BioLegend |
| **CD27** | APC-Cy7 | 356424 | BioLegend |
| **CD19** | Spark NIR 685 | 302270 | BioLegend |
| **CD38** | APC-Fire810 | 303550 | BioLegend |
| **CD122** | BV605 | 624140 | BD |
| **CD14** | BV510 | 301841 | BioLegend |
| **CD16** | BV510 | 302048 | BioLegend |
| **HLA-DR** | BV510 | 307646 | BioLegend |
| **hIgM** | BV570 | 314517 | BioLegend |
| **T-bet** | BV711 | 644819 | BioLegend |
| **CD185** | BV750 | 356942 | BioLegend |
| **CD94** | BV510 | 743949 | BD |
| **CD1c** | Pacific Blue, PB | 331507 | BioLegend |
| **CD268** | BV605 | 743571 | BD |
| **CD3** | BV570 | 300436 | BioLegend |
| **HLA-DR** | BV785 | 307641 | BioLegend |
| **CD183** | BV650 | 353729 | BioLegend |
| **TOX** | ef660 | 50-6502-80 | Invitrogen |
| **CD141** | BB630-P2 | 624294 | BD |
| **CD194** | BV480 | 746361 | BD |
| **FCER1a** | BV510 | 334626 | BioLegend |
| **CD34** | BV510 | 343527 | BioLegend |
| **hIgA** | APC | 130-113-472 | Miltenyi |
| **CD127** | PE-Fire700 | 351365 | BioLegend |
| **CD123** | SB436 | 62-1239-42 | Invitrogen |
| **FOXP3** | BV421 | 320124 | BioLegend |
| **CD3** | SB550 | 344852 | BioLegend |
| **CD56** | AF700 | 318315 | BioLegend |
| **CD197** | APC-Fire750 | 353246 | BioLegend |
| **CD57** | FITC | 359604 | BioLegend |
| **hIgD** | BV480 | 566187 | BD |
| **CD24** | BUV805 | 742010 | BD |
| **CD20** | BUV563 | 748456 | BD |
| **RORγt** | PE-ef610 | 61-6988-80 | Invitrogen |
| **CD132** | BV786 | 743443 | BD |
| **CD88** | PerCP-Cy5.5 | 344311 | BioLegend |
| **TCRα/β** | BV510 | 306734 | BioLegend |
| **CD117** | BV421 | 313215 | BioLegend |
| **TCRγ/δ** | BV510 | 331219 | BioLegend |
| **CD138** | PE | 356503 | BioLegend |
| **Integrin β7** | BV650 | 564285 | BD |
| **CD163** | PE-Cy7 | 333613 | BioLegend |
| **CD184** | PE-Dazzle 594 | 306525 | BioLegend |

## Notes

### Author Declarations

This study was approved by the responsible cantonal ethics committees in Switzerland: - BASEC ID 2017-01434: Approved by the Cantonal Ethics Committee of the Canton of Vaud (Commission cantonale d'éthique de la recherche sur l'être humain, CER-VD), Lausanne, Switzerland, and by the Cantonal Ethics Committee of the Canton of Zurich (Kantonale Ethikkommission Zürich, KEK-ZH), Zurich, Switzerland. - BASEC ID 2016-01440: Approved by the Cantonal Ethics Committee of the Canton of Zurich (Kantonale Ethikkommission Zürich, KEK-ZH), Zurich, Switzerland. All participants gave written informed consent, and the study was conducted in accordance with the Declaration of Helsinki.

